# Ten-year cardiovascular risk in Iran under six prediction model families: a nationally and provincially representative analysis of the 2021 STEPS survey

**DOI:** 10.64898/2026.11.28.26369183

**Authors:** Mohamad AlJasem, Elham Ahmadnezhad, Ali Akbari Sari

## Abstract

**Background:** Iran’s primary-care programme offers preventive treatment to adults with high predicted 10-year cardiovascular risk. How the choice of risk model changes the size, composition and geography of this group is unknown.

**Methods:** We analysed the nationally and provincially representative 2021 Iranian STEPS survey. We applied nine versions of six model families (Framingham, Globorisk, WHO 2019, SCORE2 family, Pooled Cohort Equations [PCE] and PREVENT) to adults aged 40–74 years without prior cardiovascular disease (CVD), the range common to all models. We estimated age-standardised prevalence of high risk at each model’s guideline threshold and at uniform 10% and 20% thresholds, accounting for the survey design and multiple imputation. We measured agreement with Cohen’s kappa and ranked provinces with bootstrap intervals.

**Findings:** The headline population included 10 290 participants with laboratory and 13 881 with physical measurements. Age-standardised prevalence of high risk at guideline thresholds ranged from 7·8% (95% CI 7·2–8·4) with PCE to 31·8% (95% CI 30·9–32·7) with PREVENT (≥7·5%). Crude prevalences (8·9% and 35·4%) equal 2·6 million and 10·3 million of the 29·0 million adults aged 40–74 years without CVD. At a uniform 20% threshold, the range was 4·7% to 21·5%, and PREVENT moved from the highest to the lowest estimate. Recalibration to Iranian incidence brought mean predicted risk to 7·5%–8·3%, but high-risk prevalence still ranged from 7·7% to 36·6%. Agreement on who was at high risk was moderate (median kappa 0·58, range 0·30–0·81). Provincial 95% rank intervals had a median width of 22 of 31 places. Counting adults with prior CVD (8·8%) as high risk raised national estimates by up to 8·1 points.

**Interpretation:** The number of Iranians eligible for preventive treatment depends more on the model and threshold chosen than on sex, residence or province. None of these models should replace the current tool without recalibration and validation against Iranian outcomes.

**Funding:** None.

**Research in context:** *Evidence before this study:* We searched PubMed from inception to Nov 27, 2026, without language restrictions, for studies that estimated or compared 10-year cardiovascular risk in Iran. The search combined terms for Iran, for cardiovascular risk scores and charts, and for named models (Framingham, Globorisk, SCORE2, SCORE2-Diabetes, PREVENT, pooled cohort equations, WHO and WHO/ISH charts, and IraPEN); the full strategy is in appendix section 1.8. It returned 125 records. National estimates come from the STEPS surveys of 2005–16, which used Framingham, Globorisk and WHO models. In 2016, 14·0% of adults aged 30–74 years had a Framingham 10-year risk of 20% or more,^1^ and mean laboratory-based WHO risk at ages 40–65 years fell in both sexes between 2007 and 2016.^2^ One study of the 2021 survey used Framingham alone, to compare metabolically healthy and unhealthy obesity.^3^ Risk tools disagree widely in regional cohorts. In the Yazd Health Study, Framingham classified 26·5% of adults as high risk, against 6·1% with the IraPEN tool,^4^ and in the Shahedieh cohort agreement between the WHO/ISH chart and Framingham was slight.^5^ In the national IraPEN programme, 0·6% of adults scored with the WHO/ISH chart had a risk of 20–29% and 0·9% a risk of 30% or more, and the evaluators concluded that the chart may miss people at high risk.^6^ External validations in the Tehran Lipid and Glucose Study found that the laboratory-based 2019 WHO model, SCORE2 and PREVENT underestimated risk.^7–9^ We found no study that applied SCORE2, SCORE2-Diabetes or PREVENT to a nationally representative Iranian sample.

*Added value of this study:* We applied nine versions of six contemporary model families to the same nationally and provincially representative sample, with one age range, one population, one survey design and both guideline and uniform thresholds. This separates the effect of the model from the effect of its threshold, and gives provincial rank intervals that reflect the cluster design. We also show how estimates change when people with established CVD are counted in different ways, and how risk differs between users of cigarettes and of hookah.

*Implications of all the available evidence:* National estimates of cardiovascular risk, and the number of people a programme such as IraPEN would treat, depend heavily on the model and threshold. A switch to a newer model should follow recalibration to Iranian incidence data and validation in Iranian cohorts, and surveillance reports should count people with established CVD separately.

## Introduction

Cardiovascular disease is the leading cause of death in Iran.^10,11^ The Global Burden of Disease (GBD) 2021 study estimated that deaths from CVD rose from 86 527 in 1990 to 169 582 in 2021, while the age-standardised death rate fell from 446 to 255 per 100 000.^12^ Iran’s primary-care programme for non-communicable diseases, IraPEN, identifies people for preventive treatment by their predicted 10-year cardiovascular risk.^4,13^ IraPEN uses a Persian version of the laboratory-based WHO/ISH risk chart for the WHO Eastern Mediterranean subregion B and refers people with a predicted risk of 20% or more to a physician;^4^ this chart preceded the revised WHO 2019 charts analysed here.^14^ The model and threshold used therefore decide how many people, and which people, are offered treatment.

The set of available models has grown. The WHO risk charts were revised in 2019 and recalibrated to 21 world regions.^14^ Globorisk can be recalibrated to national risk-factor and mortality data.^15,16^ The European Society of Cardiology (ESC) adopted SCORE2 and SCORE2-OP for people without diabetes,^17–19^ and SCORE2-Diabetes for people with type 2 diabetes.^20,21^ The American Heart Association introduced the PREVENT equations,^22^ which the 2025 US blood-pressure guideline uses with a 7·5% threshold.^23^ Older equations, Framingham^24^ and the Pooled Cohort Equations (PCE),^25^ remain in wide use. None of these models was derived in Iran, and in the Tehran Lipid and Glucose Study SCORE2 underestimated 10-year risk by a factor of 2·05 in men and 1·50 in women,^8^ and PREVENT underestimated risk in men until recalibrated.^9^

Ebrahimi and colleagues estimated national and provincial risk from the STEPS surveys of 2005–16.^1^ The 2021 STEPS survey provides the most recent national data with laboratory measurements.^26,27^ Comparisons between models are often confounded by differences in age range, population and threshold. We therefore compared models within one age range and one population, at guideline and uniform thresholds, and asked how much each choice changes the high-risk population, how well models agree on who and which provinces are at high risk, and how the treatment of people with established CVD changes the estimates.

## Methods

### Study design and participants

STEPS 2021 is a cross-sectional household survey of Iranian adults that followed the WHO STEPwise approach.^26,28^ Fieldwork began in early 2020, was suspended because of the COVID-19 pandemic after about 10% of the sample had been collected, and resumed in early 2021.^26^ Clusters were drawn from the national postal-code database in urban and rural areas of all 31 provinces, with provincial sample sizes allocated in proportion to population size.^27^ Of 28 821 people sampled from 3176 clusters, 28 520 were eligible and 27 874 consented and completed the questionnaire (step 1); 27 745 had physical measurements (step 2) and 18 119 gave fasting blood and urine samples (step 3).^26^ Step 3 was offered to all participants aged 25 years or older rather than to a random subsample;^26^ 18 119 of 25 202 eligible participants (71·9%) gave samples. The survey team derived weights for each step that adjust for overall non-participation, for non-response at that step, and for age, sex and area of residence.^26^ Blood pressure was the mean of the second and third of three readings.^27^

We included participants aged 30 years or older, the youngest age at which any of the models applies. The survey was approved by the ethics committee of the National Institute for Health Research (IR.TUMS.NIHR.REC.1398.006), and all participants gave written informed consent.^26,27^ This secondary analysis was approved by the ethics committee of the School of Public Health, Tehran University of Medical Sciences (IR.TUMS.SPH.REC.1402.184). The data were accessed through a trusted research environment.

### Variables

Predictors were measured blood pressure and body-mass index; total and HDL cholesterol, fasting plasma glucose, HbA1c, creatinine-based eGFR and urine albumin-to-creatinine ratio; self-reported use of blood-pressure-lowering medication and statins; and smoking. Smoking was defined as current use of any smoked tobacco (cigarettes, hookah or pipe); current use of any tobacco including smokeless products was a sensitivity analysis, and we also report results by product. Diabetes was a self-reported diagnosis, glucose-lowering medication, or fasting plasma glucose of 126 mg/dL or more; office-based models, which by design use no laboratory data, used self-report and medication only. Age at diabetes diagnosis, which SCORE2-Diabetes requires, was the self-reported age when it lay between 1 year and current age, and otherwise current age, the convention for newly diagnosed diabetes.^20^ Prior CVD was self-reported coronary heart disease (myocardial infarction, angina or revascularisation) or stroke. Variable definitions, cleaning rules and eGFR equations are given in appendix section 1.2.

### Risk models and thresholds

Scores were computed with the open-source package cvd-risk (version 2.1.0)^29^ for Framingham general CVD (laboratory and office versions),^24^ Globorisk (laboratory and office, recalibrated to Iran),^15,16^ the WHO 2019 charts (laboratory and non-laboratory, North Africa and Middle East region),^14^ the SCORE2 family,^17,18,20^ the PCE^25^ and PREVENT (base model, 10-year total CVD).^22^ In the SCORE2 family, people aged 40–69 years without diabetes were scored with SCORE2, those with diabetes with SCORE2-Diabetes, and those aged 70 years or older with SCORE2-OP. The ESC assigns countries to risk regions by WHO age-standardised CVD mortality rates;^17,20^ applying these bands to Iran’s GBD 2021 age-standardised rate of 255 per 100 000^12^ places Iran in the high-risk region, which we used. The ESC bands are defined on WHO mortality rates; Iran’s WHO rate (230 per 100 000 in 2017) is also in the high-risk band.^30^ The very-high-risk region was a sensitivity analysis. Recalibration to Iranian incidence (below) largely removes the dependence on the region. PREVENT returns no estimate when a predictor lies outside its permitted range; we truncated such values to the nearest limit, which affected 12·0% of participants in the headline population.

Each model was assessed at its guideline threshold: 20% for Framingham, Globorisk and WHO; 20% for the PCE, the high-risk category of the 2018 US cholesterol guideline;^31^ the ESC 2021 age-specific thresholds for very high risk for SCORE2 and SCORE2-OP (7·5% under 50 years, 10% at 50–69 years, 15% at 70 years or older);^19^ 20% for SCORE2-Diabetes, the lower limit of the very-high-risk category of the 2023 ESC guidelines (which also class people with diabetes and severe target-organ damage as very high risk; the primary analysis applied the score criterion only);^21^ and 7·5% for PREVENT, the risk at which the 2025 US blood-pressure guideline recommends drug treatment from a systolic pressure of 130 mm Hg (class 1).^23^ Because guideline thresholds differ, all models were also assessed at uniform thresholds of 10% and 20%.

### Populations and samples

The headline population was adults aged 40–74 years, the range covered by every model, without prior CVD. We also report three alternative populations: everyone treated as free of CVD, as in earlier national estimates;^1^ participants with prior CVD aged 45–80 years scored with SMART-REACH,^32^ a model of recurrent events; and everyone with prior CVD counted as high risk. Participants with prior CVD aged 40–44 years, below the SMART-REACH age range, (71 of 1650 participants with prior CVD) kept their primary-prevention score in this population. SMART-REACH was applied with its western European calibration and with peripheral artery disease, atrial fibrillation and heart failure set to absent (not recorded). Results within each model’s own age range are in appendix table S4 and figure S2.

Laboratory-based models were applied to step 3 participants with the laboratory weight, and office-based models to everyone with physical measurements with the physical-measurement weight (analysis A). Missing predictors were imputed 20 times by chained equations with predictive mean matching.^33^ In analysis B, laboratory values were also imputed for people outside step 3 and every model was applied to everyone with the questionnaire weight, as in earlier national estimates.^1^

### Statistical analysis

We estimated survey-weighted mean 10-year risk and prevalence of high risk nationally, by sex, residence, tobacco product, age group and province. Variance was estimated by Taylor linearisation with province as stratum and cluster as primary sampling unit, treating subgroups as domains of the full design. Estimates were combined across imputations with Rubin’s rules^34^ and Barnard–Rubin degrees of freedom;^35^ our implementation reproduced the R survey package.^36^ Estimates were directly age-standardised to the 2016 Iranian census population aged 40–74 years in 5-year groups (by age and sex for tobacco product).^37^ The number of people at high risk was the crude (not age-standardised) prevalence multiplied by the weighted population aged 40–74 years without prior CVD; table 2 gives both prevalences.

Agreement on high-risk classification was measured with survey-weighted Cohen’s kappa^38^ among step 3 participants in the headline population, with 95% CIs from a Rao–Wu cluster bootstrap.^39^ Provinces were ranked by age-standardised high-risk prevalence, and 95% rank intervals were obtained from 1000 cluster-bootstrap replicates, each paired with one imputation. Sensitivity analyses used analysis B, complete cases, random-forest imputation,^40^ any tobacco use as smoking, the ESC 2023 kidney criteria for severe target-organ damage in people with diabetes (eGFR <45 mL/min per 1·73 m², eGFR 45–59 with albumin-to-creatinine ratio 30–300 mg/g, or ratio >300 mg/g; SCORE2 family only),^21^ province by residence strata, individuals as sampling units, and the 2021 population projection and WHO world standard population^41^ for standardisation. In a further sensitivity analysis, both Framingham versions, the SCORE2 family (as one score), the PCE and PREVENT were recalibrated by sex to Iran’s 2021 incidence of ischaemic heart disease and stroke (GBD 2023)^42^ by the method used for SCORE2’s risk regions;^17^ as the models predict broader or different outcomes, this is approximate (appendix section 1.3). Cells with fewer than ten participants were suppressed, and subgroup estimates with fewer than 50 participants are not shown. The study follows STROBE^43^ and GATHER^44^ (appendix section 4).

### Role of the funding source

There was no funding source for this study.

## Results

Of 22 931 participants aged 30 years or older (12 714 women and 10 217 men), 16 637 (72·6%) took part in step 3 (table 1). Overall, 13·9% currently smoked tobacco and 8·8% reported prior CVD. The sample comprised 3152 clusters in 31 provinces, with a median of 8 participants per cluster. Design effects for national estimates ranged from 1·4 to 2·4 (appendix table S3).

**Table 1.** Characteristics of participants aged 30 years or older.

| **Characteristic** | **Overall** | **Women** | **Men** | **n observed** | **Weight** |
|---|---|---|---|---|---|
| Participants, n | 22 931 | 12 714 | 10 217 |  |  |
| of whom in the laboratory step, n | 16 637 | 9412 | 7225 |  |  |
| Age, years | 50·3 (13·5) | 49·7 (13·1) | 51·0 (14·0) | 22 931 | Questionnaire |
| BMI, kg/m<sup>2</sup> | 27·6 (5·1) | 28·5 (5·4) | 26·4 (4·5) | 22 809 | Physical measurement |
| Systolic BP, mm Hg | 128·0 (18·9) | 127·6 (19·7) | 128·6 (17·8) | 22 832 | Physical measurement |
| Diastolic BP, mm Hg | 78·9 (11·1) | 78·4 (11·2) | 79·6 (10·9) | 22 828 | Physical measurement |
| Total cholesterol, mg/dL | 173·5 (37·2) | 176·3 (37·2) | 170·1 (36·9) | 16 613 | Laboratory |
| HDL cholesterol, mg/dL | 42·2 (10·3) | 45·1 (10·5) | 38·6 (9·0) | 16 610 | Laboratory |
| Fasting plasma glucose, mg/dL | 106·7 (36·2) | 106·6 (36·2) | 106·8 (36·1) | 16 631 | Laboratory |
| HbA1c, % | 6·1 (1·2) | 6·1 (1·2) | 6·1 (1·2) | 16 519 | Laboratory |
| eGFR (CKD-EPI 2021), mL/min per 1·73 m<sup>2</sup> | 93·9 (17·7) | 94·8 (17·8) | 92·9 (17·5) | 16 609 | Laboratory |
| UACR, mg/g, median (IQR) | 4·8 (2·9–9·7) | 5·5 (3·3–10·8) | 4·1 (2·6–8·0) | 16 181 | Laboratory |
| Urban residence | 75·7 | 76·0 | 75·4 | 22 931 | Questionnaire |
| Current smoking (cigarette, hookah or pipe) | 13·9 | 4·2 | 26·0 | 22 887 | Questionnaire |
| Current use of any tobacco (including smokeless) | 14·2 | 4·2 | 26·7 | 22 887 | Questionnaire |
| Diabetes (self-report, medication or FPG ≥126 mg/dL) | 17·2 | 18·7 | 15·5 | 16 637 | Laboratory |
| Self-reported diabetes diagnosis | 12·5 | 14·3 | 10·2 | 22 911 | Questionnaire |
| Taking BP-lowering medication | 20·0 | 23·2 | 16·0 | 22 914 | Questionnaire |
| Taking a statin | 10·7 | 12·8 | 8·1 | 22 890 | Questionnaire |
| Prior coronary heart disease (myocardial infarction, angina or revascularisation) | 8·0 | 6·4 | 9·9 | 22 889 | Questionnaire |
| Prior stroke | 1·7 | 1·4 | 2·0 | 22 889 | Questionnaire |
| Prior CVD (coronary heart disease or stroke) | 8·8 | 7·2 | 10·9 | 22 889 | Questionnaire |
| Current tobacco product |  |  |  | 22 887 | Questionnaire |
| None | 85·8 | 95·8 | 73·3 |  |  |
| Cigarette only | 10·1 | 0·8 | 21·7 |  |  |
| Hookah only | 3·6 | 3·3 | 3·9 |  |  |
| Cigarette and hookah | 0·2 | 0·0 | 0·3 |  |  |
| Other only | 0·4 | 0·1 | 0·8 |  |  |
| Education |  |  |  | 22 771 | Questionnaire |
| No schooling | 16·1 | 20·5 | 10·5 |  |  |
| 1–7 years | 27·2 | 28·8 | 25·1 |  |  |
| 7–12 years | 18·7 | 16·2 | 21·9 |  |  |
| 12+ years | 38·1 | 34·5 | 42·6 |  |  |
| Wealth index (national quintile) |  |  |  | 21 741 | Questionnaire |
| Q1 | 19·3 | 20·7 | 17·6 |  |  |
| Q2 | 20·7 | 22·2 | 19·0 |  |  |
| Q3 | 19·0 | 18·0 | 20·1 |  |  |
| Q4 | 19·9 | 19·0 | 20·9 |  |  |
| Q5 | 21·1 | 20·0 | 22·3 |  |  |

*Weighted mean (SD) or weighted %; n observed = participants with the measurement; weight = the survey weight used (questionnaire, physical-measurement or laboratory weight). Raw measured data (no imputation). Education categories are those of the survey codebook (0, 1–7, 7–12 and 12+ years of schooling), which does not state where exactly 7 and 12 years fall.*

The headline population comprised 10 290 step 3 participants (laboratory-based models) and 13 881 participants with physical measurements (office-based models). In this population, the age-standardised prevalence of high risk at guideline thresholds ranged from 7·8% (95% CI 7·2–8·4) with PCE to 31·8% (95% CI 30·9–32·7) with PREVENT, a 4·1-fold difference (table 2, figure 1). The crude prevalences under these two models, 8·9% and 35·4%, correspond to 2·6 million and 10·3 million people. The laboratory version of Framingham classified 17·6% (95% CI 16·8–18·5) as high risk and the office version 21·5% (95% CI 20·9–22·1); the SCORE2 family classified 15·7% (95% CI 14·9–16·5), laboratory Globorisk 13·1% (95% CI 12·6–13·6) and the WHO laboratory model 11·0% (95% CI 10·3–11·6). Mean 10-year risk ranged from 6·7% with PREVENT to 13·5% with office Framingham.

**Figure 1.**
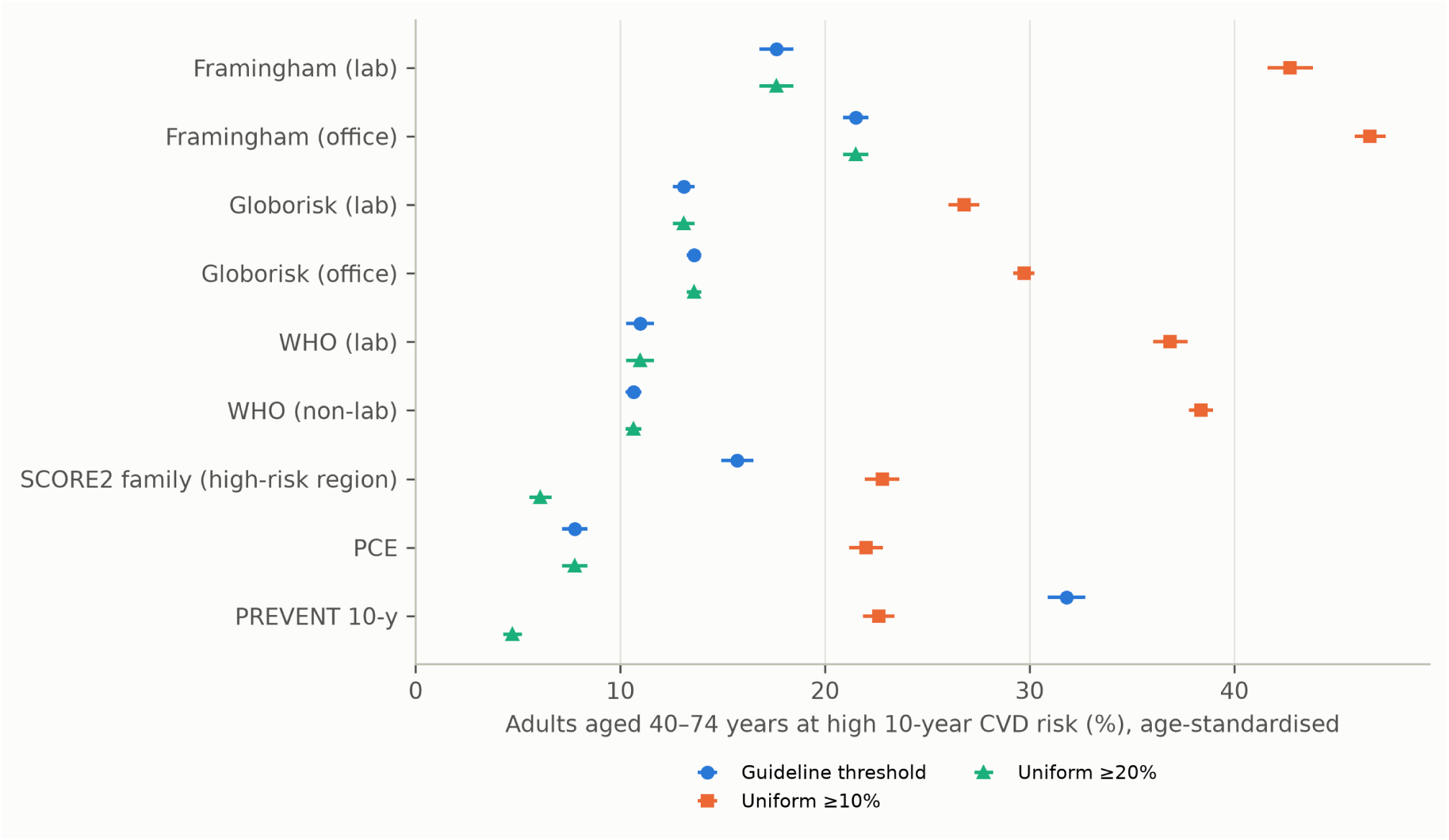
Age-standardised prevalence of high 10-year cardiovascular risk by model at the guideline threshold and at uniform 10% and 20% thresholds. Adults aged 40–74 years without prior CVD. Bars are 95% CIs.

**Table 2.** Ten-year CVD risk and high-risk prevalence by model.

| **Model** | **High-risk threshold** | **Mean 10-year risk, %, all** | **Mean 10-year risk, %, women** | **Mean 10-year risk, %, men** | **At high risk, %, all** | **At high risk, %, women** | **At high risk, %, men** | **At high risk, crude %, all** | **People at high risk, millions** |
|---|---|---|---|---|---|---|---|---|---|
| Framingham (lab) | ≥20% | 12·2 (12·0–12·5) | 8·9 (8·7–9·1) | 16·5 (16·1–16·9) | 17·6 (16·8–18·5) | 9·4 (8·5–10·3) | 27·9 (26·5–29·3) | 19·6 (18·5–20·7) | 5·70 (5·38–6·02) |
| Framingham (office) | ≥20% | 13·5 (13·3–13·7) | 10·3 (10·1–10·5) | 17·7 (17·5–18·0) | 21·5 (20·9–22·1) | 13·4 (12·7–14·2) | 31·8 (30·8–32·8) | 24·2 (23·3–25·0) | 7·01 (6·77–7·25) |
| Globorisk (lab) | ≥20% | 9·0 (8·8–9·2) | 8·3 (8·1–8·5) | 10·0 (9·8–10·2) | 13·1 (12·6–13·6) | 12·5 (11·8–13·2) | 13·9 (13·1–14·6) | 15·3 (14·2–16·3) | 4·43 (4·12–4·73) |
| Globorisk (office) | ≥20% | 9·7 (9·6–9·8) | 8·7 (8·6–8·8) | 11·0 (10·9–11·2) | 13·6 (13·3–14·0) | 12·7 (12·3–13·1) | 14·8 (14·3–15·4) | 16·1 (15·3–16·8) | 4·66 (4·45–4·87) |
| WHO (lab) | ≥20% | 9·9 (9·8–10·0) | 9·4 (9·3–9·6) | 10·6 (10·4–10·8) | 11·0 (10·3–11·6) | 9·3 (8·5–10·1) | 13·1 (12·0–14·2) | 12·6 (11·6–13·5) | 3·65 (3·37–3·93) |
| WHO (non-lab) | ≥20% | 10·2 (10·1–10·2) | 9·5 (9·4–9·6) | 11·1 (11·0–11·2) | 10·6 (10·2–11·0) | 8·5 (8·1–8·9) | 13·3 (12·7–14·0) | 12·3 (11·6–12·9) | 3·56 (3·38–3·75) |
| SCORE2 family | ESC very high risk* | 6·9 (6·7–7·0) | 6·3 (6·1–6·5) | 7·6 (7·4–7·8) | 15·7 (14·9–16·5) | 12·3 (11·4–13·2) | 20·2 (18·8–21·6) | 18·0 (16·9–19·2) | 5·23 (4·90–5·56) |
| PCE | ≥20% | 6·8 (6·6–6·9) | 4·7 (4·6–4·8) | 9·5 (9·2–9·7) | 7·8 (7·2–8·4) | 4·0 (3·4–4·5) | 12·3 (11·3–13·4) | 8·9 (8·1–9·7) | 2·58 (2·34–2·82) |
| PREVENT 10-y | ≥7·5% | 6·7 (6·5–6·8) | 6·2 (6·0–6·3) | 7·3 (7·2–7·5) | 31·8 (30·9–32·7) | 29·4 (28·2–30·6) | 35·1 (33·7–36·4) | 35·4 (34·0–36·8) | 10·27 (9·87–10·68) |

*Ages 40–74 years, age-standardised to the 2016 census population aged 40–74, prior CVD excluded, laboratory models in the laboratory step (laboratory weight), office models in everyone measured (physical-measurement weight); % (95% CI). Participants: 10 290 (laboratory models) and 13 881 (office models). People at high risk = crude prevalence × weighted population aged 40–74 without prior CVD (29·0 million). PCE = Pooled Cohort Equations. \*SCORE2 family, ESC high-risk region: SCORE2 and SCORE2-OP at the ESC 2021 very-high-risk thresholds (<50 years ≥7·5%, 50–69 years ≥10%, ≥70 years ≥15%); SCORE2-Diabetes ≥20%.*

The threshold changed the ranking of models. At a uniform 20% threshold, prevalence ranged from 4·7% with PREVENT to 21·5% with office Framingham, and the SCORE2 family fell to 6·1%. At 10%, prevalence ranged from 22·0% to 46·6% (appendix table S1).

Men had a higher prevalence than women under every model (figure 2, appendix table S5). The difference was largest with laboratory Framingham, at 27·9% (95% CI 26·5–29·3) in men and 9·4% (95% CI 8·5–10·3) in women, and smallest with laboratory Globorisk, at 13·9% (95% CI 13·1–14·6) and 12·5% (95% CI 11·8–13·2). Urban and rural residents had similar estimates under every model; with the SCORE2 family, 15·6% and 16·0% (appendix table S6). Current smokers had a much higher prevalence than non-users. Standardised by age and sex, 32·6% (95% CI 28·0–37·1) of people who smoked only cigarettes and 35·4% (95% CI 31·0–39·8) of people who smoked only hookah were at high risk with laboratory Framingham, against 15·3% (95% CI 14·5–16·1) of non-users; with laboratory Globorisk the figures were 22·4% (95% CI 18·2–26·6), 25·2% (95% CI 21·9–28·5) and 12·3% (95% CI 11·8–12·8). Hookah-only smokers had the higher estimate under eight of nine models, with overlapping 95% CIs under all of them (appendix table S8); estimates standardised by age only are in appendix table S7.

**Figure 2.**
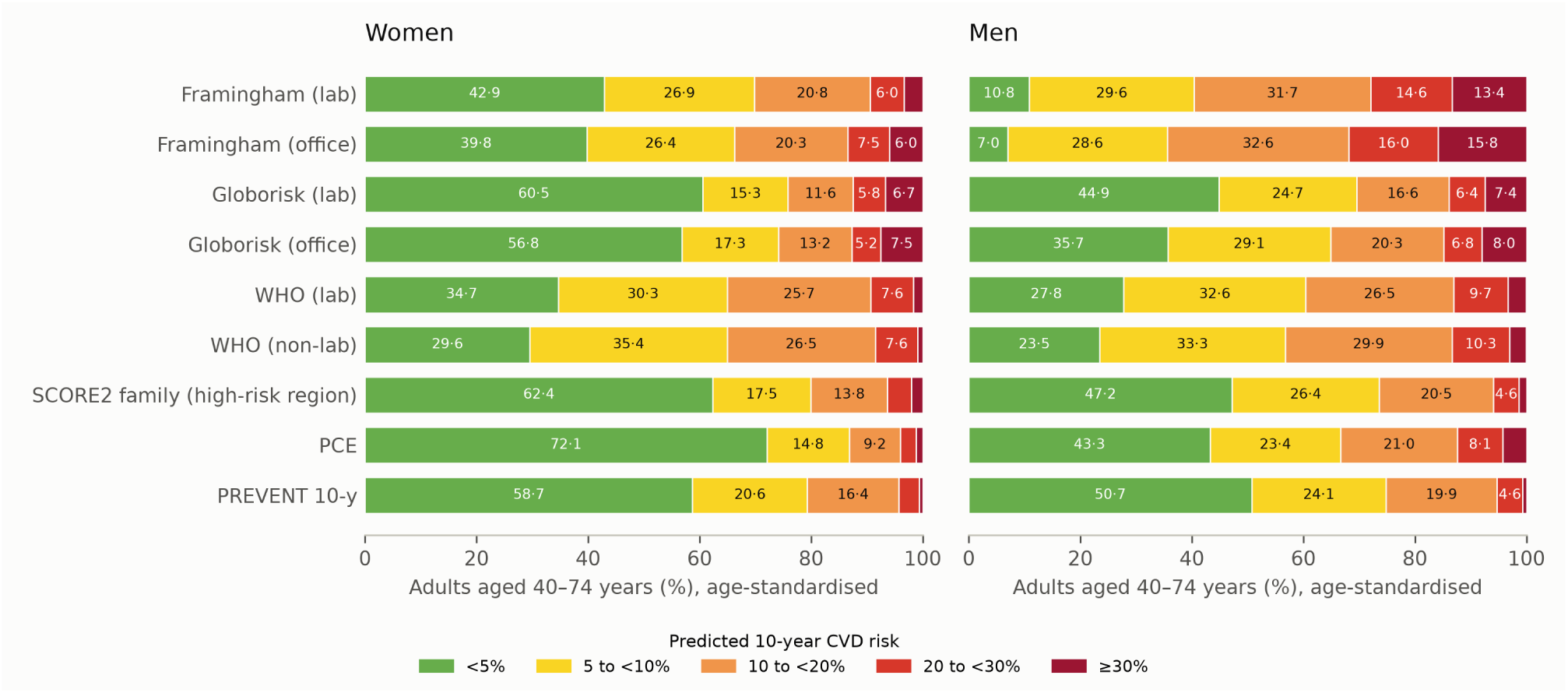
Distribution of predicted 10-year cardiovascular risk across five risk bands, by model and sex. Adults aged 40–74 years without prior CVD, age-standardised to the 2016 census population of the same sex. Numbers are percentages; segments under 4·5% are not labelled.

The models also distributed adults differently across risk bands (figure 2): the share in the lowest band differed widely between models in both sexes, and in every model it fell steeply with age (appendix figure S3).

Models agreed moderately on who was at high risk (figure 3). Among 10 290 step 3 participants, kappa at guideline thresholds ranged from 0·30 to 0·81 (median 0·58), and at a uniform 20% threshold from 0·29 to 0·81 (median 0·54). Agreement was highest between Globorisk and WHO laboratory models and lowest between PREVENT and the other models at the uniform threshold.

**Figure 3.**
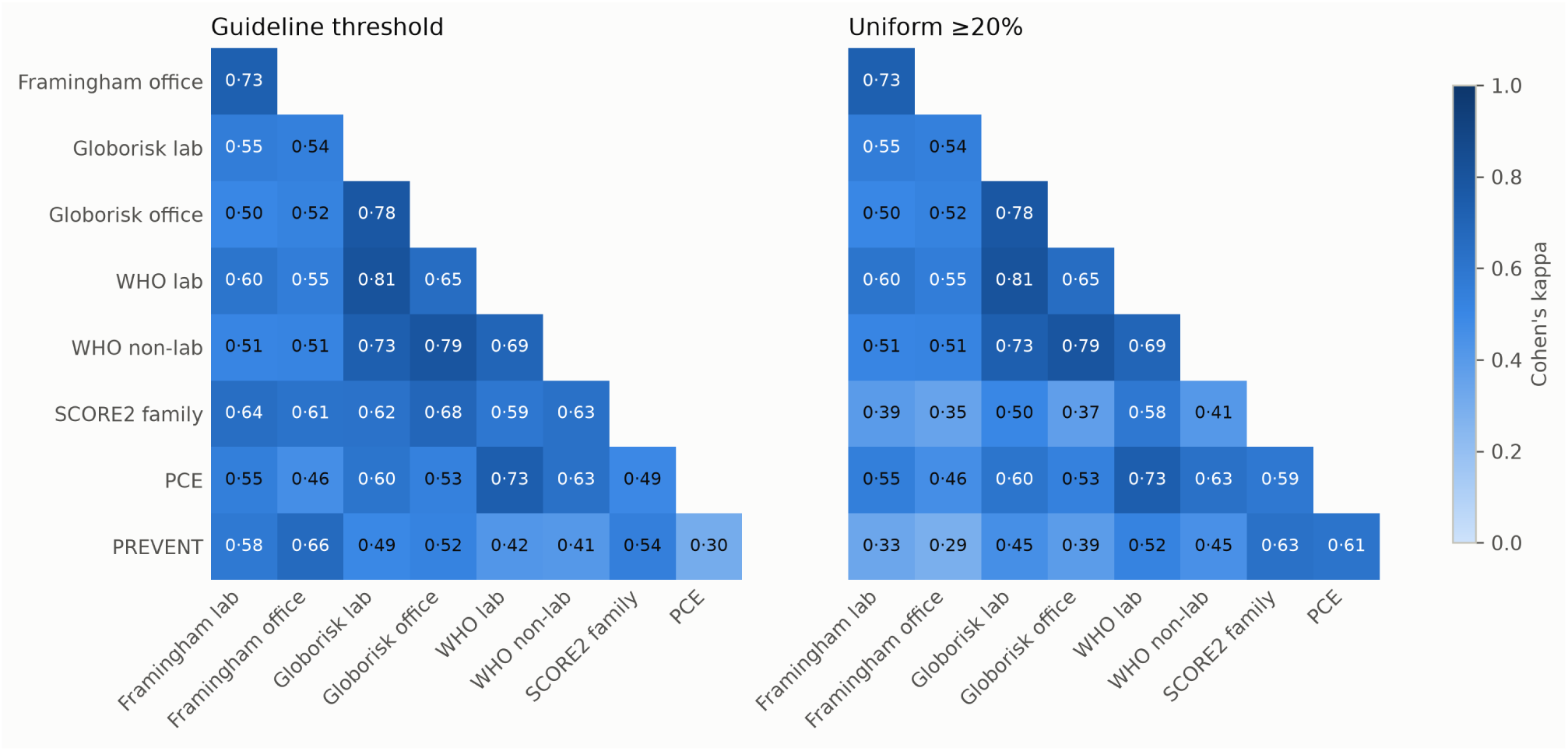
Agreement between models on high-risk classification (survey-weighted Cohen’s kappa, averaged over 20 imputations) at guideline thresholds and at a uniform 20% threshold. Step 3 participants aged 40–74 years without prior CVD. Kappa is symmetric, so only the lower triangle is shown; 95% CIs are in appendix tables S12–S14.

Provincial estimates differed less than estimates between models (figure 4). With laboratory Framingham, high-risk prevalence ranged from Alborz (11·7%) to Hormozgan (23·5%), and with PREVENT from East Azerbaijan (27·2%) to Hormozgan (35·6%). Rank intervals were wide: the median 95% rank interval spanned 22 of 31 places, and under no model could any province be placed among the top five with 95% confidence (appendix tables S15–S16, figure S1).

**Figure 4.**
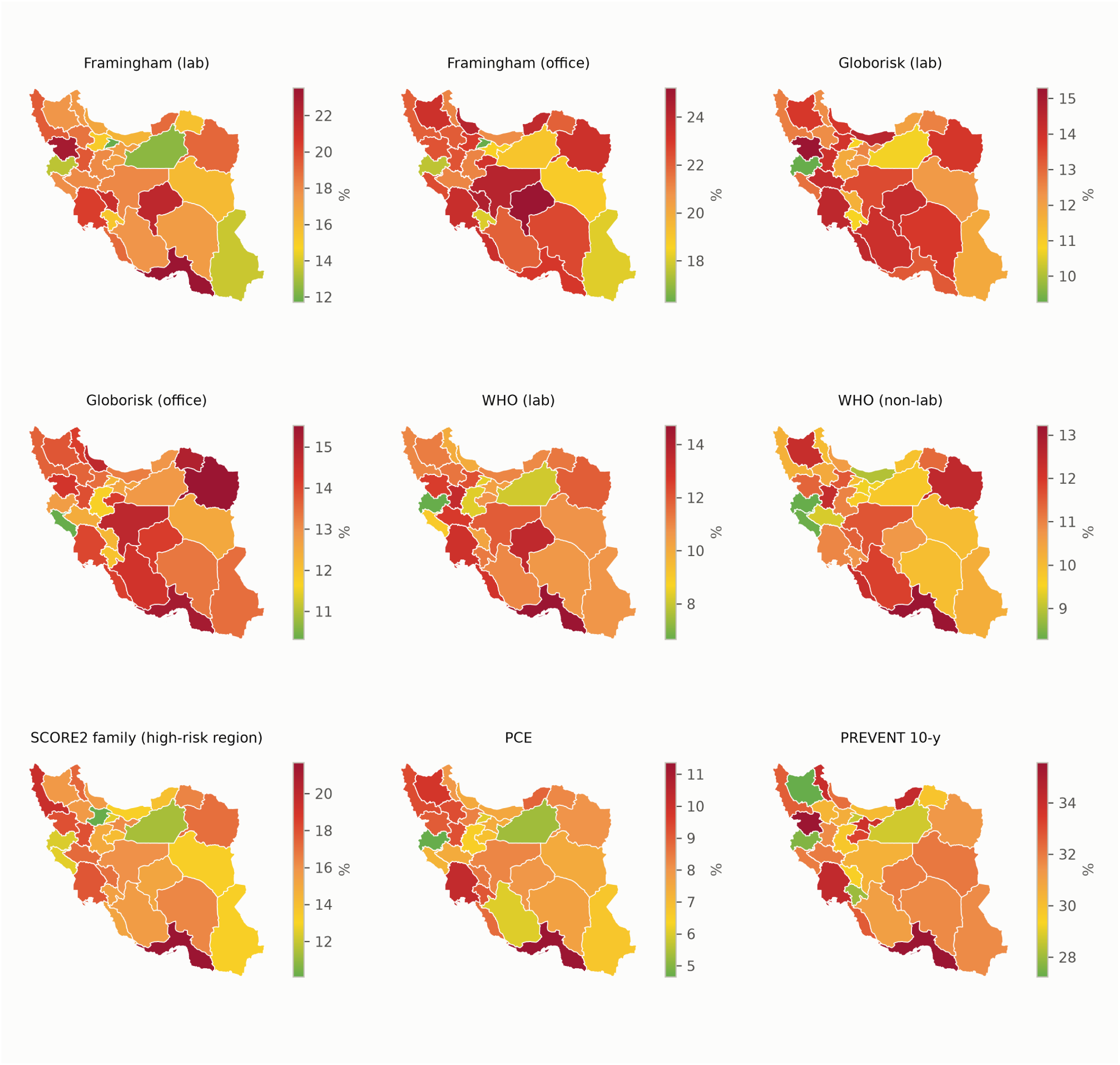
Age-standardised prevalence of high 10-year cardiovascular risk by province and model. Adults aged 40–74 years without prior CVD. Each panel has its own colour scale, so colours cannot be compared between panels, and provincial 95% rank intervals were wide (appendix table S15). Appendix figure S4 shows three models on one scale. Boundaries © OpenStreetMap contributors, geoBoundaries (ODbL).

How people with prior CVD were counted changed national estimates (figure 5, appendix table S2). Treating everyone as free of CVD raised laboratory Framingham prevalence from 17·6% to 18·7%. Compared with the headline population, scoring participants with prior CVD aged 45–80 years with SMART-REACH raised prevalence by 2·0 to 5·7 percentage points across models, and counting everyone with prior CVD as high risk raised it by 4·4 to 8·1 points. Among the 1284 step 3 participants aged 45–80 years with prior CVD, mean SMART-REACH 10-year risk was 31·3% (95% CI 30·4–32·1), and 84·9% (95% CI 82·1–87·8) had a risk of 20% or more. Of 2031 participants of all ages with prior CVD, 297 were outside the SMART-REACH age range (appendix table S11).

**Figure 5.**
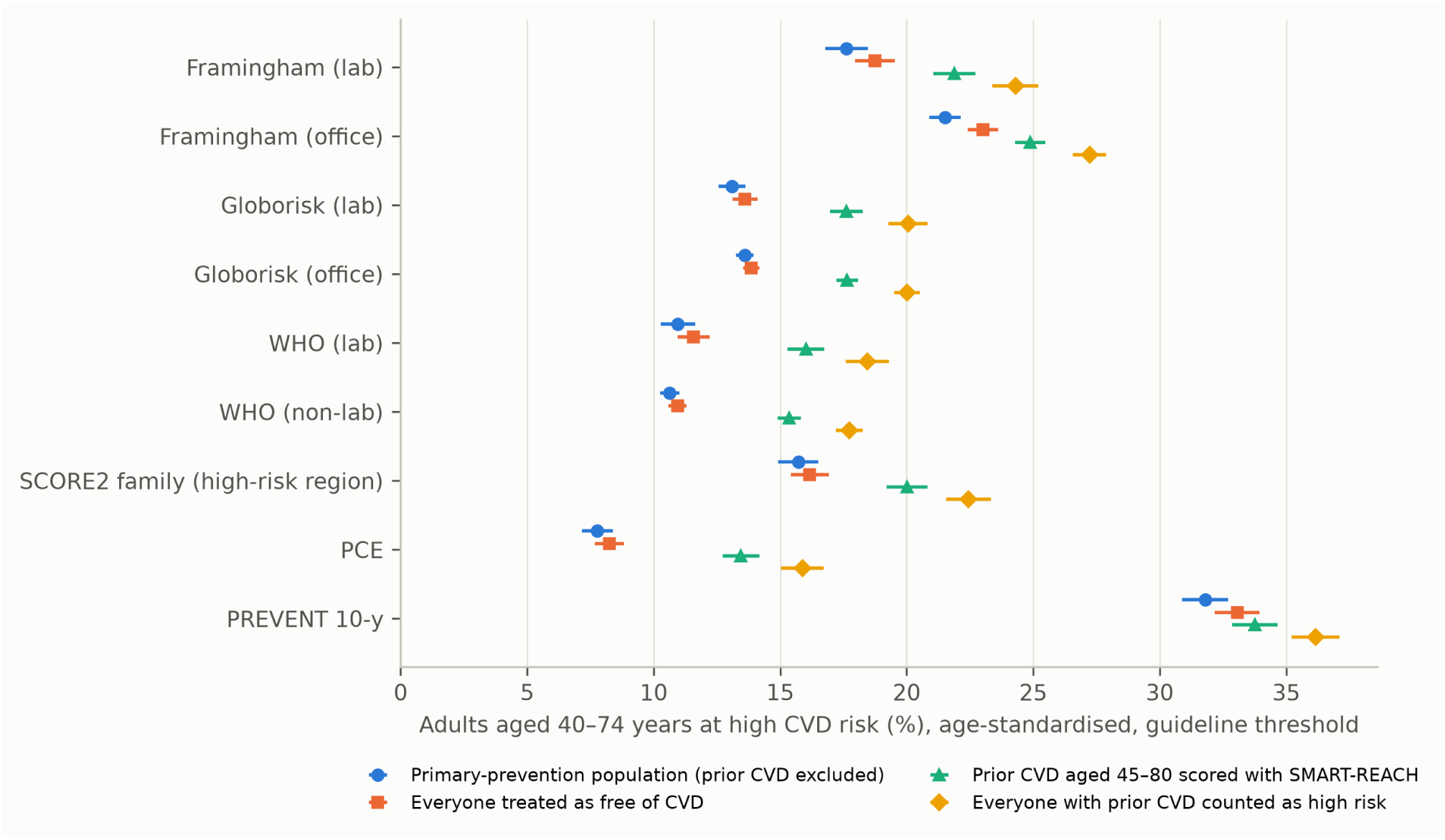
Age-standardised prevalence of high 10-year cardiovascular risk under four definitions of the population: prior CVD excluded (headline); everyone treated as free of CVD; prior CVD aged 45–80 years scored with SMART-REACH (those aged 40–44 years keep their primary-prevention score); everyone with prior CVD counted as high risk. Adults aged 40–74 years, guideline thresholds. Bars are 95% CIs.

Estimates were robust to the handling of missing data and to the survey design (appendix tables S9–S10). Analysis B changed headline prevalence by at most 1·0 percentage points, complete-case analysis by 0·1, random-forest imputation by <0·1, and counting any tobacco use as smoking by 0·1. Classing people with diabetes and severe kidney damage as very high risk raised the SCORE2-family estimate by 0·3 points, to 16·0% (95% CI 15·2–16·8); with the very-high-risk region, 40·4% (95% CI 39·4–41·4) of the headline population were at high risk. Recalibration to Iranian incidence moved the estimates in opposite directions: Framingham fell from 17·6% to 9·6% (95% CI 9·0–10·3) (laboratory) and from 21·5% to 9·4% (95% CI 8·9–9·9) (office), the SCORE2 family rose from 15·7% to 19·6% (95% CI 18·7–20·5) and PREVENT from 31·8% to 36·6% (95% CI 35·7–37·6), and the PCE was almost unchanged at 7·7% (95% CI 7·1–8·3). Before recalibration, age-standardised predicted risk was 1·47–1·79 times the expected risk with laboratory and office Framingham in women and men, and 0·74–0·95 times with the SCORE2 family, PCE and PREVENT in men (appendix table S17). Recalibration brought mean risks closer together: laboratory Framingham fell from 12·2% to 8·3%, and the SCORE2 family, PCE and PREVENT rose to 7·7%, 7·5% and 7·7%. High-risk prevalence still ranged from 7·7% to 36·6% across models. Province by residence strata changed CI widths by a median factor of 1·00; treating individuals rather than clusters as sampling units changed them by a median factor of 0·98, because most of the design effect came from unequal weights (Kish factor 1·96 for laboratory and 1·25 for office models) rather than clustering (1·03–1·21; appendix table S3). The 2021 projection and the WHO world population changed estimates by up to 0·8 and 4·2 points.

## Discussion

In a nationally representative sample of Iranian adults, the share at high 10-year cardiovascular risk depended more on model and threshold than on sex, residence or province. Among adults aged 40–74 years without CVD, between 2·6 million and 10·3 million people were at high risk depending on the model. Models agreed only moderately on who those people were, and provinces could rarely be ranked with confidence.

The threshold explains much of the disagreement. PREVENT predicted the lowest mean risk of any model but, at the 7·5% threshold of the 2025 US guideline,^23^ classified the largest share as high risk; at a uniform 20% it classified the smallest. The 7·5% threshold was set for PREVENT’s US calibration, and PREVENT underestimated risk in men in the Tehran cohort,^9^ so neither number should be read as Iran’s true high-risk prevalence. Similarly, SCORE2’s age-specific thresholds made the SCORE2 family more inclusive than a uniform 20% cut-off would. At uniform thresholds, the models still differed by a factor of 4·6 at 20% and 2·1 at 10%, so the threshold does not explain all of the difference.

The models differ in the outcome predicted, the cohorts from which they were derived and whether they were recalibrated.^22,24,25^ Globorisk and the WHO models were recalibrated to Iranian or regional incidence and risk-factor data,^14,16^ which may explain why they agreed most closely and predicted similar risk in women and men. Framingham and PCE, derived in US cohorts, gave a much larger sex difference. Our findings extend the disagreement reported in the Yazd Health Study, where Framingham and IraPEN classified 26·5% and 6·1% of adults as high risk,^4^ to nine models and a nationally representative sample.

Ebrahimi and colleagues reported that 14·0% of adults aged 30–74 years had a Framingham risk of 20% or more in 2016, without excluding prior CVD.^1^ Using the same Framingham model, age range and population, we estimated 16·2% (95% CI 15·3–17·0) for 2021. The analyses differ in imputation and laboratory data handling, so we do not read the difference as a trend. Unlike Ebrahimi and colleagues, who found higher risk in urban residents,^1^ we found almost no urban–rural difference after age-standardisation.

Smokers of cigarettes only and of hookah only both had a much higher high-risk prevalence than non-users, and after standardisation for age and sex the two groups did not differ clearly. Risk models record smoking as yes or no and cannot distinguish products, so these results describe the predicted, not the true, risk of hookah use.

How people with prior CVD are counted matters. They made up 8·8% of adults, and counting them as high risk, as guidelines recommend for secondary prevention,^19^ raised national prevalence by up to 8·1 percentage points. Most participants aged 45–80 years with prior CVD had a SMART-REACH 10-year recurrence risk of 20% or more. Surveillance reports should present this group separately rather than score it with primary-prevention models.

Replacing IraPEN’s current tool would change the number and identity of people offered treatment without changing the population’s true risk. Model choice should therefore rest on evidence of calibration in Iran, not on recency, and the available evidence suggests that SCORE2 and PREVENT need local recalibration.^8,9^ Recalibration to incidence estimates alone does not settle the choice: it brought mean risks close together, but high-risk prevalence still ranged from 7·7% to 36·6% because the thresholds differ. The provincial rank intervals show that the survey supports national and broad regional comparisons but not league tables of provinces.

Strengths include a recent survey representative of all 31 provinces, with laboratory measurements; nine model versions applied with one open-source implementation to one population and age range; both guideline and uniform thresholds; and sensitivity analyses for each major analytical choice.

It also has limitations. Without follow-up of participants for cardiovascular events, we could describe disagreement between models but could not assess their calibration or discrimination in Iran. Our recalibration matched mean predicted risk by age and sex to GBD incidence, which is modelled, includes recurrent events and covers only ischaemic heart disease and stroke, so recalibrated estimates are approximate. Prior CVD, smoking and treatment were self-reported. Statin users (11·2% of the headline population) were included; excluding them changed high-risk prevalence by at most 1·0 percentage point (appendix table S10). Missing or implausible age at diabetes diagnosis was set to current age, which may underestimate SCORE2-Diabetes risk. The SMART-REACH predictors that were not recorded would raise recurrence risk. The WHO models were calibrated to a region rather than to Iran, the PCE were applied with the equations for White individuals, and PREVENT required truncation of out-of-range predictors. Laboratory-based models rest on the 71·9% of eligible participants who gave samples; the laboratory weight adjusts for non-response,^26^ but may not remove differences in health between those who did and did not give samples. Step 3 participants resembled all participants aged 40–74 years, and office models gave similar high-risk prevalence in both groups (office Framingham 24·1% and 24·2%; appendix table S18). Office models scored people with prior CVD outside step 3 with SMART-REACH using imputed laboratory values. The survey was done during the COVID-19 pandemic, which may have affected participation.^26^

The population at high cardiovascular risk in Iran is not a fixed quantity. Before a national programme adopts any of these models, it should be recalibrated and validated against Iranian outcomes, and national reports should state the model and threshold used.

## Data Availability

The datasets used in this study are available from the National Institute for Health Research of Iran on reasonable request. Aggregate estimates are in the appendix.

## Declarations

### Contributors

MA conceptualised the study, curated the data, designed the methodology, wrote the software, did the formal analysis, prepared the figures and wrote the original draft. EA and AAS supervised the work and reviewed and edited the manuscript. MA accessed and verified the data. All authors read and approved the final manuscript and had final responsibility for the decision to submit for publication.

### Declaration of interests

MA developed cvd-risk, the open-source package used to compute the risk scores in this study, and receives no income from it. EA and AAS declare no competing interests.

### Ethics

The survey was approved by the ethics committee of the National Institute for Health Research (IR.TUMS.NIHR.REC.1398.006) and participants gave written informed consent; this secondary analysis was approved by the ethics committee of the School of Public Health, Tehran University of Medical Sciences (IR.TUMS.SPH.REC.1402.184).

## Acknowledgments

We thank the team behind the 2021 STEPS survey, whose work made this study possible.

---

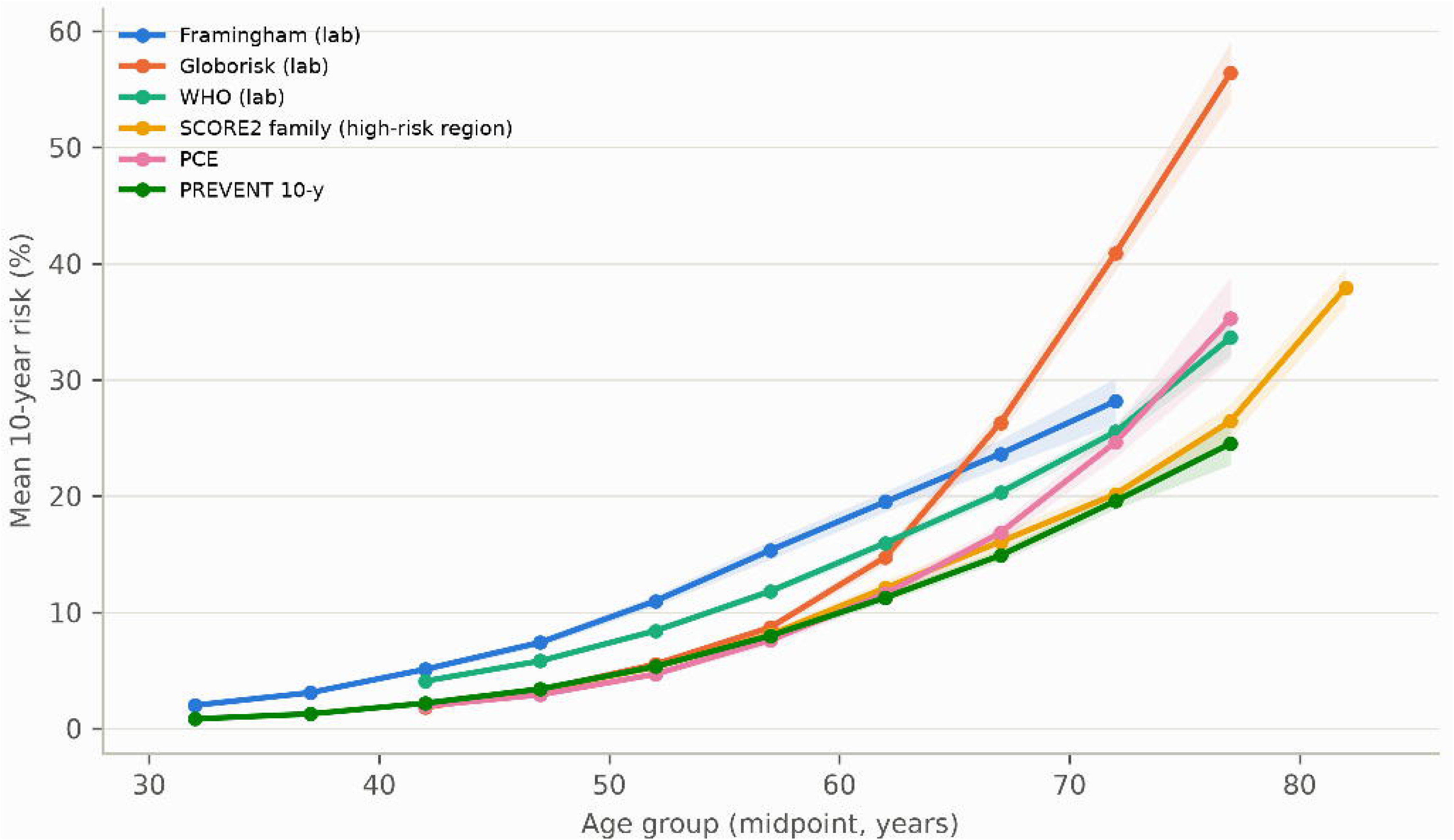

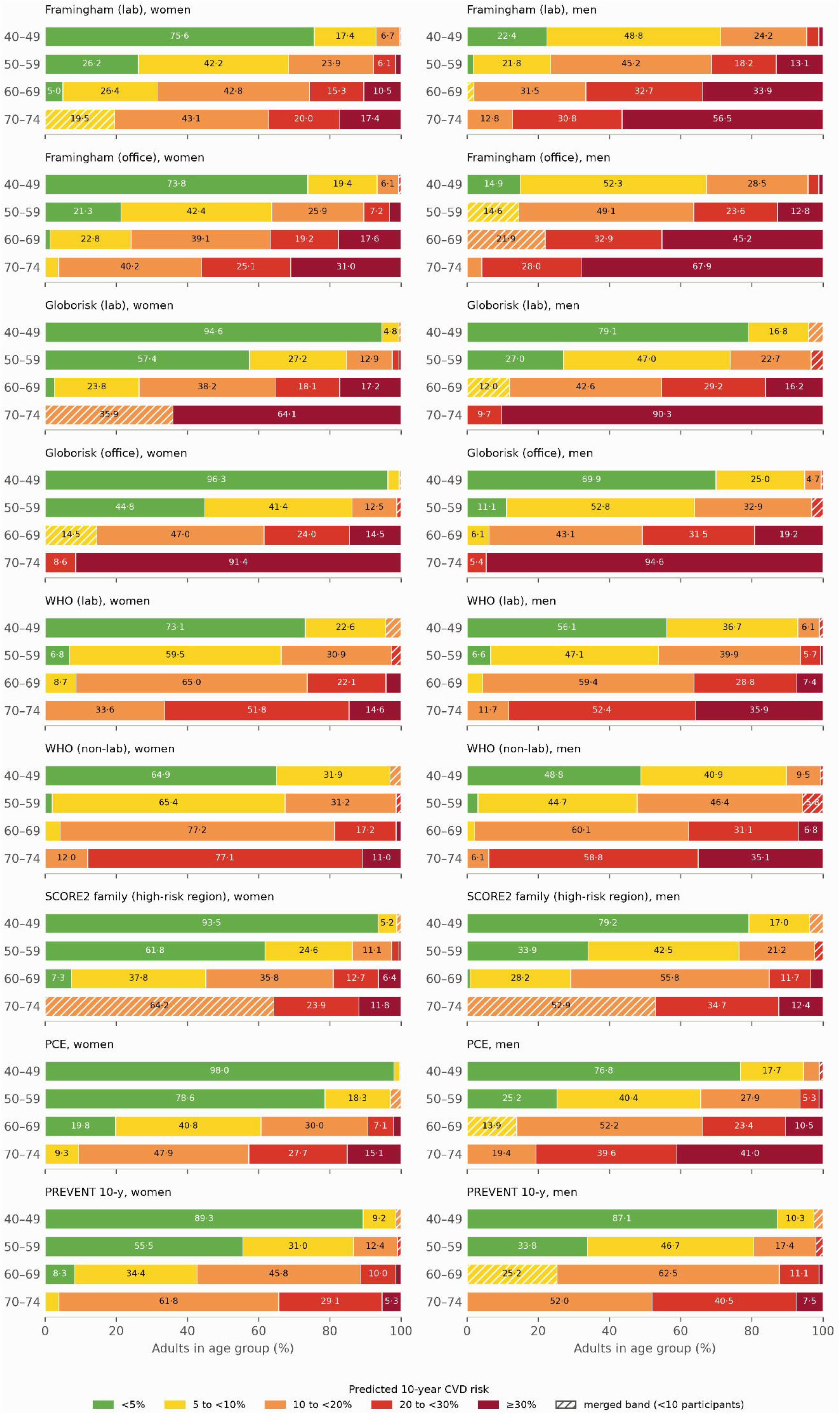

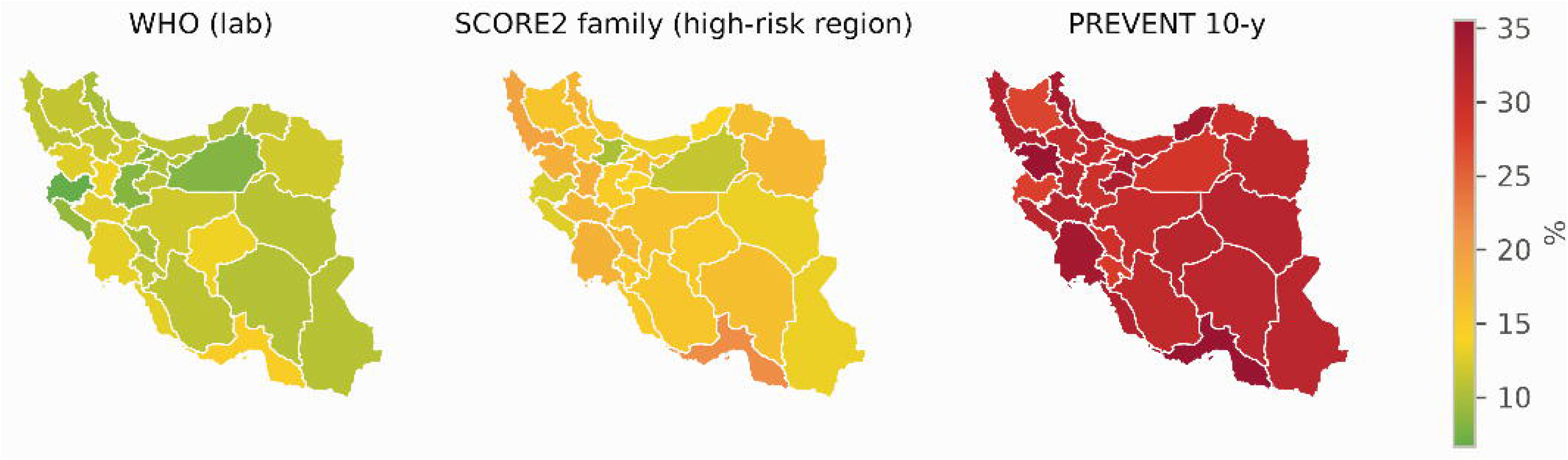

## Notes

### Competing Interest Statement

The authors have declared no competing interest.

