## Supplementary appendix for "Ten-year cardiovascular risk in Iran under six prediction model families: a nationally and provincially representative analysis of the 2021 STEPS survey"

### 1 Supplementary methods

#### 1.1 Survey and samples

The 2021 STEPS survey sampled 28 821 people from 3176 clusters in urban and rural areas of the 31 provinces; 28 520 were eligible and 27 874 consented.[1] A later report gives 28 584 people selected.[2] Clusters were drawn from the national postal-code database,[2] with provincial sample sizes in proportion to population size; each cluster was planned with ten participants and, after the COVID-19 suspension, completed with nine.[1] Fieldwork began in early 2020, was suspended after about 10% of the sample had been collected, and resumed in early 2021.[1] The survey was funded by the National Institute for Health Research, Tehran University of Medical Sciences (grant 241/M/9839).[1] Step 1 (questionnaire) and step 2 (physical measurements) covered adults aged 18 years or older; step 3 (fasting blood and urine samples, analysed in one central laboratory) was limited to participants aged 25 years or older.[2] The data provide three weights: a questionnaire weight, a physical-measurement weight and a laboratory weight (zero for participants without step 3). The survey team derived the weights in four stages: for overall non-response (no participation at all), for non-response at each step (questionnaire, physical measurements, laboratory), for age, sex and area of residence, and a final weight for each step combining the three; the formulae are in supplementary file 2 of the protocol.[1] Laboratory-based models used the laboratory weight and office-based models the physical-measurement weight (analysis A); analysis B used the questionnaire weight. The analysis dataset has 25 202 participants aged 25 years or older (the ages eligible for step 3), of whom 18 119 (71·9%) took part in step 3, in 3152 clusters with participants.

We analysed participants aged 30 years or older (22 931). The headline population was participants aged 40–74 years without prior CVD.

#### 1.2 Variables and cleaning

As in the analysis of the earlier Iranian STEPS surveys,[3] values outside the range observed in the Third National Health and Nutrition Examination Survey (NHANES III) were set to missing; the limits below are the minimum and maximum values listed in the NHANES III examination and laboratory data file documentation.[4,5] eGFR has no NHANES III entry and was limited to 5–200 mL/min per 1·73 $m^2$. When diastolic blood pressure was equal to or above systolic pressure, both were set to missing. In yes/no follow-up questions, the skip code meaning that the gate question was answered “no” was recoded as “no”.

| Variable | Range kept |
| --- | --- |
| Height, cm | 73·6–206·5 |
| Weight, kg | 2·8–241·8 |
| Body-mass index, $kg/m^2$ | 7·3–79·6 |
| Systolic blood pressure, mm Hg | 53–244 |
| Diastolic blood pressure, mm Hg | 6–142 |
| Total cholesterol, mg/dL | 59–702 |
| HDL cholesterol, mg/dL | 8–196 |
| Fasting plasma glucose, mg/dL | 35·4–642·6 |
| HbA1c, % | 2·8–16·2 |
| eGFR, mL/min per 1·73 $m^2$ | 5–200 |

**Smoking.** The primary definition was current smoking of any smoked tobacco product (cigarettes, hookah or pipe), derived from the current-product questions. A sensitivity analysis used current use of any tobacco, including smokeless products. For subgroup analyses, current users were grouped as cigarettes only, hookah only, cigarettes and hookah, and other products only.

**Diabetes.** For laboratory-based models: self-reported diagnosis, glucose-lowering medication (oral drugs or insulin), or fasting plasma glucose of 126 mg/dL or more. For office-based models, which use no laboratory data by design: self-reported diagnosis or glucose-lowering medication.

**Prior CVD.** Self-reported coronary heart disease (myocardial infarction, angina or coronary revascularisation) or stroke. Table S11 shows the number of participants with prior CVD by age group and condition.

**Kidney function.** The survey supplies eGFR from the CKD-EPI 2009 equation with the non-Black coefficients.[6] SCORE2-Diabetes was developed with this equation[7] and used it directly. For PREVENT, which uses the race-free CKD-EPI 2021 equation,[8,9] and for SMART-REACH, which uses serum creatinine,[10] we recovered serum creatinine by exact algebraic inversion of the 2009 equation (non-Black coefficients) and recalculated eGFR with the 2021 equation.

**HbA1c and age at diabetes diagnosis (SCORE2-Diabetes).** HbA1c was converted from % to mmol/mol as (HbA1c − 2·15) × 10·929. Age at diagnosis was the self-reported age when it lay between 1 year and current age; otherwise (diabetes detected by medication or glucose only, or an implausible recorded age) it was set to current age, the convention for newly diagnosed diabetes.[7]

#### 1.3 Risk models

All scores were computed with cvd-risk version 2.1.0.[11]

| Model | Age range, years | Outcome | Calibration | Guideline threshold |
| --- | --- | --- | --- | --- |
| Framingham general CVD, laboratory and office[12] | 30–74 | Total CVD | Original (US) | ≥20% |
| Globorisk, laboratory and office[13,14] | 40–80 | Fatal and non-fatal CVD | Iran, 2020 | ≥20% |
| WHO 2019, laboratory and non-laboratory[15] | 40–80 | Fatal and non-fatal CVD | North Africa and Middle East region | ≥20% |
| SCORE2 (no diabetes)[16] | 40–69 | Fatal and non-fatal CVD | ESC high-risk region | <50 years ≥7·5%; 50–69 years ≥10%[17] |
| SCORE2-Diabetes[7] | 40–69 | Fatal and non-fatal CVD | ESC high-risk region | ≥20% (very high; score criterion only)[18] |
| SCORE2-OP[19] | 70–89 | Fatal and non-fatal CVD | ESC high-risk region | ≥15%[17] |
| Pooled Cohort Equations (White equations)[20] | 40–79 | Hard atherosclerotic CVD | Original (US) | ≥20% |
| PREVENT base, 10-year[9] | 30–79 | Total CVD | Original (US) | ≥7·5%[21] |
| PREVENT base, 30-year[9] | 30–59 | Total CVD | Original (US) | ≥45%[3] |
| SMART-REACH[10] | 45–80, prior CVD | Recurrent myocardial infarction, stroke or vascular death | Western Europe | ≥20% |

All models were also assessed at uniform thresholds of 10% and 20%. In a sensitivity analysis of the SCORE2 family at guideline thresholds, people with diabetes were also classed as very high risk if they had severe kidney damage as defined in table 7 of the ESC 2023 guidelines: eGFR <45 mL/min per 1·73 $m^2$, eGFR 45–59 with urine albumin-to-creatinine ratio 30–300 mg/g, or ratio >300 mg/g.[18] eGFR was the CKD-EPI 2009 value used for

SCORE2-Diabetes. The guideline’s fourth criterion, microvascular damage in at least three sites, was not measured in STEPS, so this analysis may still undercount people at very high risk. The SCORE2 risk region follows the ESC rule of standardised CVD mortality (high-risk band 150–299 per 100 000);[16] Iran’s GBD 2021 age-standardised CVD death rate was 255 per 100 000.[22] Results with the very-high-risk region are in table S4 (each model’s own age range).

**PREVENT truncation.** PREVENT returns no estimate when a predictor lies outside its permitted range. We truncated total cholesterol to 130–320 mg/dL, HDL cholesterol to 20–100 mg/dL, systolic blood pressure to 90–200 mm Hg, body-mass index to 18·5–39·99 $kg/m^2$ and eGFR to 15–150 mL/min per 1·73 $m^2$ (and, for the full model, UACR and HbA1c to their permitted ranges). Age was never truncated. Truncation affected 12·0% of the headline population; untruncated and full-model results are in table S4.

**SMART-REACH.** Peripheral artery disease, atrial fibrillation and heart failure were not recorded and were set to absent, which can only lower predicted risk. In analysis A, office-based models were combined with SMART-REACH scores that, for people with prior CVD outside step 3, used imputed laboratory values.

**Recalibration to Iranian incidence.** Framingham, the SCORE2 family, the PCE and PREVENT were developed outside Iran and were not recalibrated to it. A sensitivity analysis recalibrated them in the way SCORE2 was recalibrated to its risk regions.[16] For each model and sex, the complementary log–log of the expected 10-year risk was regressed on the complementary log–log of the survey-weighted mean predicted risk across 5-year age groups from 40 to 74 years, among people without prior CVD (analysis A sample and weights, imputations 1–20). Each score was then transformed with the fitted intercept and slope, and thresholds were left unchanged. Globorisk and the WHO models were already recalibrated to Iran or its region and were left unchanged. Expected risk came from GBD 2023 estimates of 2021 incidence rates for Iran of ischaemic heart disease and stroke, the outcomes the models share, by sex and 5-year age group (GBD Results Tool).[23] It was computed as ten years of cumulative incidence, five at the rate of the person’s age group and five at the rate of the next. Three simplifications apply. Competing non-cardiovascular deaths were ignored, and GBD incidence includes recurrent events, so expected risk is slightly overstated. Framingham and PREVENT predict broader outcomes (including heart failure, and for Framingham angina and claudication), so recalibrating them to ischaemic heart disease and stroke lowers their predictions more than a like-for-like outcome would. Table S17 gives the ratio of predicted to expected risk before recalibration by model, sex and age group; the results after recalibration are in tables S9–S10.

#### 1.4 Populations

| Round | Population | Definition |
| --- | --- | --- |
| 0 (headline) | Primary-prevention population | Participants with prior CVD excluded |
| 1 | Everyone treated as free of CVD | All participants scored with primary-prevention models |
| 2 | Prior CVD scored with SMART-REACH | Participants with prior CVD aged 45–80 years assigned their SMART-REACH risk; others with prior CVD keep their primary-prevention score |
| 3 | All prior CVD high risk | Everyone with prior CVD counted as high risk |

#### 1.5 Missing data

In analysis A, laboratory-based models were applied to step 3 participants with the laboratory weight and office-based models to everyone with physical measurements with the physical-measurement weight. Remaining missing predictors were imputed 20 times by multivariate imputation by chained equations with predictive mean matching,[24] implemented in statsmodels. The imputation model included every risk-model predictor plus age, sex, province, residence, education, wealth index and the survey weight; urine albumin-to-creatinine ratio, glucose and HbA1c were imputed on the log scale. Before choosing a method, we compared chained equations, random-forest imputation (miceforest)[25] and Amelia II[26] by masking observed values. Chained equations and miceforest performed equally well; chained equations were chosen under a rule set before the comparison and miceforest was kept as a sensitivity analysis. Amelia II overestimated diabetes prevalence among imputed values and was not used. In analysis B, laboratory values were also imputed for participants outside step 3, and every model was applied to everyone with the questionnaire weight. Agreement statistics used the analysis A imputations (step 3 participants only).

#### 1.6 Variance, pooling and standardisation

Variances were estimated by Taylor linearisation with province as stratum and cluster as primary sampling unit (with-replacement approximation), with 31 strata and 3152 clusters (complete-data degrees of freedom 3121). Subgroups and age ranges were treated as domains of the full design, so clusters with no participants in a domain still contributed to the variance. No stratum had a single cluster. Estimates from the 20 imputations were combined with Rubin’s rules,[27] with Barnard–Rubin small-sample degrees of freedom.[28] Our implementation agreed with the R survey package (svydesign with nested clusters, svymean, svyby and svystandardize)[29] to a relative difference below $10^{-6}$ for means, prevalences, provincial estimates, standardised estimates and step 3 domain estimates (validate_survey_r.py).

Estimates were directly age-standardised to the 2016 Iranian census population aged 40–74 years in 5-year age groups,[30] with weights renormalised over the age groups present in a domain. Sex-specific estimates used the census population of the same sex; all other subgroups used the both-sexes standard (the WHO world standard has no sex-specific version). Sensitivity analyses used the 2021 official projection and the WHO world standard population.[31]

Cohen’s kappa was computed with the laboratory weight in each imputation;[32] its variance came from 500 Rao–Wu rescaling bootstrap replicates (resampling $n_h - 1$ clusters within each province),[33] pooled across imputations with Rubin’s rules. Provincial 95% rank intervals came from 1000 bootstrap replicates of the age-standardised provincial prevalence, each replicate paired with one imputation in turn, so that the intervals reflect sampling and imputation uncertainty.

#### 1.7 Disclosure control

Analyses ran on the authors’ computers and produced aggregate output only. Cells with fewer than ten participants were suppressed, including cells that could be derived by subtraction, and subgroup estimates based on fewer than 50 participants are not shown.

#### 1.8 Literature search

For the Research in context panel, PubMed was searched on Nov 27, 2026, from inception, without language restrictions, with this query (title and abstract fields):

```
(Iran[tiab] OR Iranian[tiab]) AND ("cardiovascular risk"[tiab] OR "cardiovascular disease
risk"[tiab] OR "CVD risk"[tiab] OR "risk score"[tiab] OR "risk scores"[tiab] OR "risk
prediction"[tiab] OR "risk chart"[tiab] OR "risk charts"[tiab]) AND (Framingham[tiab] OR
Globorisk[tiab] OR SCORE2[tiab] OR "SCORE2-Diabetes"[tiab] OR PREVENT[tiab] OR "pooled cohort"
[tiab] OR "WHO/ISH"[tiab] OR "World Health Organization"[tiab] OR "WHO risk"[tiab] OR
IraPEN[tiab]) AND ("1900/01/01"[dp] : "2026/11/27"[dp])
```

The search returned 125 records. Titles were screened for studies that estimated, compared or validated 10-year cardiovascular risk models in Iranian populations, and the abstracts of relevant records were read. Records cited in the panel were checked against their abstracts.

### 2 Supplementary tables

#### Table S1. High-risk prevalence at guideline and uniform thresholds

| Model | Guideline threshold | Uniform ≥10% | Uniform ≥20% |
| --- | --- | --- | --- |
| Framingham (lab) | 17·6 (16·8–18·5) | 42·7 (41·6–43·8) | 17·6 (16·8–18·5) |
| Framingham (office) | 21·5 (20·9–22·1) | 46·6 (45·9–47·4) | 21·5 (20·9–22·1) |
| Globorisk (lab) | 13·1 (12·6–13·6) | 26·8 (26·0–27·5) | 13·1 (12·6–13·6) |
| Globorisk (office) | 13·6 (13·3–14·0) | 29·7 (29·2–30·2) | 13·6 (13·3–14·0) |
| WHO (lab) | 11·0 (10·3–11·6) | 36·9 (36·0–37·7) | 11·0 (10·3–11·6) |
| WHO (non-lab) | 10·6 (10·2–11·0) | 38·4 (37·8–39·0) | 10·6 (10·2–11·0) |
| SCORE2 family (high-risk region) | 15·7 (14·9–16·5) | 22·8 (22·0–23·6) | 6·1 (5·5–6·6) |
| PCE | 7·8 (7·2–8·4) | 22·0 (21·2–22·8) | 7·8 (7·2–8·4) |
| PREVENT 10-y | 31·8 (30·9–32·7) | 22·6 (21·9–23·4) | 4·7 (4·3–5·2) |

*Ages 40–74 years, age-standardised to the 2016 census population aged 40–74, prior CVD excluded, laboratory models in the laboratory step (laboratory weight), office models in everyone measured (physical-measurement weight); % (95% CI).*

#### Table S2. High-risk prevalence under four definitions of the population

| Model | Primary-prevention population (prior CVD excluded) | Everyone treated as free of CVD | Prior CVD aged 45–80 scored with SMART-REACH | Everyone with prior CVD counted as high risk |
| --- | --- | --- | --- | --- |
| Framingham (lab) | 17·6 (16·8–18·5) | 18·7 (18·0–19·5) | 21·9 (21·1–22·7) | 24·3 (23·4–25·2) |
| Framingham (office) | 21·5 (20·9–22·1) | 23·0 (22·4–23·6) | 24·9 (24·3–25·5) | 27·2 (26·6–27·9) |
| Globorisk (lab) | 13·1 (12·6–13·6) | 13·6 (13·1–14·1) | 17·6 (17·0–18·3) | 20·1 (19·3–20·8) |
| Globorisk (office) | 13·6 (13·3–14·0) | 13·9 (13·5–14·2) | 17·6 (17·2–18·1) | 20·0 (19·5–20·5) |
| WHO (lab) | 11·0 (10·3–11·6) | 11·6 (10·9–12·2) | 16·0 (15·3–16·7) | 18·4 (17·6–19·3) |
| WHO (non-lab) | 10·6 (10·2–11·0) | 10·9 (10·6–11·3) | 15·4 (14·9–15·8) | 17·7 (17·2–18·3) |
| SCORE2 family (high-risk region) | 15·7 (14·9–16·5) | 16·2 (15·4–16·9) | 20·0 (19·2–20·8) | 22·4 (21·5–23·3) |
| PCE | 7·8 (7·2–8·4) | 8·3 (7·7–8·8) | 13·4 (12·7–14·2) | 15·9 (15·0–16·7) |
| PREVENT 10-y | 31·8 (30·9–32·7) | 33·1 (32·2–34·0) | 33·8 (32·9–34·7) | 36·2 (35·2–37·1) |

*Ages 40–74 years, age-standardised to the 2016 census population aged 40–74, laboratory models in the laboratory step (laboratory weight), office models in everyone measured (physical-measurement weight); % (95% CI). Columns: round 0–3, see Methods.*

#### Table S3. Design effects and fractions of missing information (national, crude)

| Model | Mean risk: design effect | Mean risk: FMI | High risk: design effect | High risk: FMI | High risk: weighting (Kish) | High risk: clustering |
| --- | --- | --- | --- | --- | --- | --- |
| Framingham (lab) | 2·00 | 0·001 | 2·03 | 0·009 | 1·96 | 1·03 |
| Framingham (office) | 1·40 | 0·000 | 1·37 | 0·000 | 1·25 | 1·10 |
| Globorisk (lab) | 2·14 | 0·000 | 2·28 | 0·004 | 1·96 | 1·16 |
| Globorisk (office) | 1·54 | 0·000 | 1·44 | 0·000 | 1·25 | 1·15 |
| WHO (lab) | 2·19 | 0·000 | 2·20 | 0·004 | 1·96 | 1·12 |
| WHO (non-lab) | 1·60 | 0·000 | 1·36 | 0·000 | 1·25 | 1·09 |
| SCORE2 family (high-risk region) | 2·10 | 0·001 | 2·38 | 0·003 | 1·96 | 1·21 |
| PCE | 2·00 | 0·000 | 2·32 | 0·001 | 1·96 | 1·18 |
| PREVENT 10-y | 2·04 | 0·000 | 2·28 | 0·001 | 1·96 | 1·16 |

*Design: 31 strata (provinces), 3152 clusters (PSUs); complete-data df 3121. High risk at guideline thresholds, ages 40–74 years, prior CVD excluded. Weighting = Kish’s* $1 + CV^2$ *of the weights (headline population, imputation 1); clustering = design effect ÷ weighting.*

#### Table S4. Results within each model’s own age range

| Model | Ages | Round 0, mean | Round 0, high risk | Round 1, mean | Round 1, high risk | Round 2, mean | Round 2, high risk |
| --- | --- | --- | --- | --- | --- | --- | --- |
| Framingham (lab) | 30–74 | 8·3 (8·1–8·4) | 10·5 (10·0–11·0) | 8·5 (8·4–8·6) | 11·2 (10·7–11·7) | 8·9 (8·7–9·0) | 13·1 (12·6–13·6) |
| Framingham (office) | 30–74 | 9·1 (9·0–9·2) | 12·8 (12·4–13·2) | 9·4 (9·3–9·5) | 13·7 (13·4–14·1) | 9·5 (9·4–9·6) | 14·8 (14·5–15·2) |
| Globorisk (lab) | 40–80 | 10·8 (10·6–10·9) | 16·3 (15·8–16·8) | 10·9 (10·8–11·1) | 16·8 (16·3–17·3) | 11·8 (11·6–11·9) | 20·7 (20·1–21·3) |
| Globorisk (office) | 40–80 | 11·4 (11·3–11·5) | 16·8 (16·5–17·1) | 11·5 (11·4–11·6) | 17·0 (16·7–17·4) | 12·3 (12·1–12·4) | 20·7 (20·3–21·1) |
| WHO (lab) | 40–80 | 10·8 (10·7–10·9) | 14·2 (13·5–14·9) | 10·9 (10·8–11·0) | 14·8 (14·2–15·4) | 12·1 (12·0–12·3) | 19·1 (18·4–19·8) |
| WHO (non-lab) | 40–80 | 11·1 (11·0–11·2) | 13·9 (13·6–14·3) | 11·2 (11·1–11·2) | 14·2 (13·9–14·6) | 12·3 (12·2–12·4) | 18·5 (18·0–18·9) |
| SCORE2 family (high-risk region) | 40–89 | 8·9 (8·8–9·1) | 22·2 (21·5–23·0) | 9·1 (9·0–9·3) | 22·7 (22·0–23·4) | 10·6 (10·4–10·8) | 26·2 (25·5–27·0) |
| SCORE2 family (very-high-risk region) | 40–89 | 14·8 (14·6–14·9) | 45·1 (44·2–46·1) | 15·0 (14·9–15·2) | 45·4 (44·5–46·3) | 15·6 (15·4–15·8) | 46·1 (45·1–47·0) |
| PCE | 40–79 | 7·8 (7·6–8·0) | 10·6 (9·8–11·4) | 8·0 (7·9–8·2) | 11·2 (10·5–11·8) | 9·4 (9·2–9·6) | 16·2 (15·4–17·0) |
| PREVENT 10-y | 30–79 | 4·8 (4·8–4·9) | 21·0 (20·4–21·5) | 5·0 (4·9–5·1) | 21·7 (21·2–22·2) | 5·9 (5·8–6·0) | 22·1 (21·6–22·7) |
| PREVENT 10-y (full) | 30–79 | 4·7 (4·6–4·8) | 19·3 (18·7–19·8) | 4·9 (4·8–5·0) | 20·0 (19·5–20·6) | 5·8 (5·7–5·9) | 20·6 (20·1–21·2) |
| PREVENT 30-y | 30–59 | 14·7 (14·5–14·9) | 2·3 (2·0–2·6) | 14·9 (14·7–15·1) | 2·7 (2·4–3·0) | 14·6 (14·4–14·7) | 4·0 (3·6–4·3) |
| PREVENT 10-y (untruncated) | 30–79 | 4·8 (4·7–4·8) | 20·6 (20·0–21·1) | 4·9 (4·8–5·0) | 21·2 (20·6–21·8) | 6·0 (5·8–6·1) | 21·9 (21·3–22·4) |

*Age-standardised to the 2016 census within each range; % (95% CI).*

#### Table S5. By sex

| Model | Measure | Women | Men |
| --- | --- | --- | --- |
| Framingham (lab) | Mean risk | 8·9 (8·7–9·1) | 16·5 (16·1–16·9) |
| Framingham (lab) | High risk | 9·4 (8·5–10·3) | 27·9 (26·5–29·3) |
| Framingham (office) | Mean risk | 10·3 (10·1–10·5) | 17·7 (17·5–18·0) |
| Framingham (office) | High risk | 13·4 (12·7–14·2) | 31·8 (30·8–32·8) |
| Globorisk (lab) | Mean risk | 8·3 (8·1–8·5) | 10·0 (9·8–10·2) |
| Globorisk (lab) | High risk | 12·5 (11·8–13·2) | 13·9 (13·1–14·6) |
| Globorisk (office) | Mean risk | 8·7 (8·6–8·8) | 11·0 (10·9–11·2) |
| Globorisk (office) | High risk | 12·7 (12·3–13·1) | 14·8 (14·3–15·4) |
| WHO (lab) | Mean risk | 9·4 (9·3–9·6) | 10·6 (10·4–10·8) |
| WHO (lab) | High risk | 9·3 (8·5–10·1) | 13·1 (12·0–14·2) |
| WHO (non-lab) | Mean risk | 9·5 (9·4–9·6) | 11·1 (11·0–11·2) |
| WHO (non-lab) | High risk | 8·5 (8·1–8·9) | 13·3 (12·7–14·0) |
| SCORE2 family (high-risk region) | Mean risk | 6·3 (6·1–6·5) | 7·6 (7·4–7·8) |
| SCORE2 family (high-risk region) | High risk | 12·3 (11·4–13·2) | 20·2 (18·8–21·6) |
| PCE | Mean risk | 4·7 (4·6–4·8) | 9·5 (9·2–9·7) |
| PCE | High risk | 4·0 (3·4–4·5) | 12·3 (11·3–13·4) |
| PREVENT 10-y | Mean risk | 6·2 (6·0–6·3) | 7·3 (7·2–7·5) |
| PREVENT 10-y | High risk | 29·4 (28·2–30·6) | 35·1 (33·7–36·4) |

*Ages 40–74 years, age-standardised to the 2016 census population aged 40–74, prior CVD excluded, laboratory models in the laboratory step (laboratory weight), office models in everyone measured (physical-measurement weight); % (95% CI).*

#### Table S6. Urban and rural residents

| Model | Measure | Urban | Rural |
| --- | --- | --- | --- |
| Framingham (lab) | Mean risk | 12·2 (11·9–12·5) | 12·4 (12·0–12·8) |
| Framingham (lab) | High risk | 17·5 (16·5–18·5) | 18·0 (16·7–19·4) |
| Framingham (office) | Mean risk | 13·5 (13·3–13·7) | 13·7 (13·3–14·0) |
| Framingham (office) | High risk | 21·4 (20·7–22·1) | 21·9 (20·6–23·2) |
| Globorisk (lab) | Mean risk | 9·0 (8·8–9·2) | 9·0 (8·8–9·3) |
| Globorisk (lab) | High risk | 13·1 (12·5–13·8) | 13·0 (12·2–13·8) |
| Globorisk (office) | Mean risk | 9·6 (9·5–9·7) | 9·8 (9·6–10·0) |
| Globorisk (office) | High risk | 13·6 (13·2–14·0) | 13·5 (12·8–14·2) |
| WHO (lab) | Mean risk | 9·9 (9·8–10·0) | 10·0 (9·8–10·2) |
| WHO (lab) | High risk | 11·0 (10·1–11·8) | 10·9 (10·0–11·8) |
| WHO (non-lab) | Mean risk | 10·1 (10·0–10·2) | 10·3 (10·1–10·5) |
| WHO (non-lab) | High risk | 10·6 (10·2–11·0) | 10·8 (10·0–11·6) |
| SCORE2 family (high-risk region) | Mean risk | 6·9 (6·7–7·1) | 6·7 (6·5–6·9) |
| SCORE2 family (high-risk region) | High risk | 15·6 (14·7–16·6) | 16·0 (14·8–17·2) |
| PCE | Mean risk | 6·8 (6·6–6·9) | 6·8 (6·6–7·0) |
| PCE | High risk | 7·8 (7·0–8·5) | 7·8 (6·9–8·7) |
| PREVENT 10-y | Mean risk | 6·7 (6·5–6·8) | 6·6 (6·5–6·8) |
| PREVENT 10-y | High risk | 32·2 (31·1–33·3) | 30·5 (29·1–31·9) |

*Ages 40–74 years, age-standardised to the 2016 census population aged 40–74, prior CVD excluded, laboratory models in the laboratory step (laboratory weight), office models in everyone measured (physical-measurement weight); % (95% CI).*

#### Table S7. By current tobacco product, age-standardised

| Model | Measure | None | Cigarette only | Hookah only | Cigarette and hookah | Other only |
|---|---|---|---|---|---|---|
| Framingham (lab) | Mean risk | 10·7 (10·5–10·9) | 23·0 (22·1–23·9) | 18·4 (17·0–19·8) | — | 13·6 (11·2–16·1) |
| Framingham (lab) | High risk | 13·9 (13·1–14·7) | 44·6 (42·0–47·2) | 32·1 (26·9–37·3) | — | 18·8 (9·5–28·1) |
| Framingham (office) | Mean risk | 11·9 (11·8–12·1) | 24·3 (23·7–24·9) | 21·2 (19·7–22·6) | — | 14·7 (12·3–17·1) |
| Framingham (office) | High risk | 17·3 (16·7–17·9) | 49·0 (47·2–50·8) | 39·9 (35·9–44·0) | — | 24·5 (16·0–32·9) |
| Globorisk (lab) | Mean risk | 8·4 (8·2–8·5) | 12·5 (12·0–13·0) | 14·6 (13·5–15·8) | — | 9·8 (8·5–11·1) |
| Globorisk (lab) | High risk | 12·2 (11·7–12·7) | 18·1 (16·2–20·0) | 25·7 (21·6–29·9) | — | 12·0 (8·2–15·8) |
| Globorisk (office) | Mean risk | 9·0 (8·9–9·1) | 13·6 (13·3–14·0) | 15·4 (14·7–16·1) | — | 10·3 (9·1–11·5) |
| Globorisk (office) | High risk | 12·6 (12·3–13·0) | 19·1 (17·8–20·4) | 24·7 (21·5–28·0) | — | 14·7 (11·2–18·2) |
| WHO (lab) | Mean risk | 9·2 (9·1–9·4) | 13·9 (13·5–14·3) | 15·5 (14·8–16·3) | — | 9·7 (8·6–10·9) |
| WHO (lab) | High risk | 9·1 (8·5–9·8) | 22·7 (20·2–25·1) | 27·2 (23·1–31·4) | — | 10·8 (4·9–16·7) |
| WHO (non-lab) | Mean risk | 9·4 (9·3–9·4) | 14·9 (14·6–15·2) | 16·2 (15·7–16·7) | — | 9·8 (8·8–10·9) |
| WHO (non-lab) | High risk | 8·7 (8·4–9·1) | 22·5 (20·9–24·1) | 27·0 (23·5–30·5) | — | 13·8 (7·6–20·1) |
| SCORE2 family (high-risk region) | Mean risk | 6·2 (6·1–6·4) | 10·7 (10·3–11·1) | 11·6 (10·9–12·4) | — | 6·6 (5·6–7·6) |
| SCORE2 family (high-risk region) | High risk | 12·2 (11·6–12·9) | 37·4 (34·7–40·1) | 40·0 (33·0–47·0) | — | 16·7 (10·2–23·2) |
| PCE | Mean risk | 5·9 (5·7–6·0) | 12·8 (12·2–13·4) | 11·3 (10·3–12·3) | — | 8·1 (6·7–9·6) |
| PCE | High risk | 6·4 (5·8–7·0) | 17·9 (15·4–20·5) | 14·0 (10·2–17·7) | — | 10·9 (4·9–16·9) |
| PREVENT 10-y | Mean risk | 6·2 (6·1–6·3) | 9·2 (8·9–9·6) | 9·8 (9·2–10·5) | — | 6·7 (5·6–7·8) |
| PREVENT 10-y | High risk | 29·5 (28·6–30·5) | 45·4 (42·9–47·9) | 47·0 (42·0–51·9) | — | 32·0 (22·0–42·0) |

*Ages 40–74 years, age-standardised to the 2016 census population aged 40–74, prior CVD excluded, laboratory models in the laboratory step (laboratory weight), office models in everyone measured (physical-measurement weight); % (95% CI). Standardised by age only, with the both-sexes standard (not by sex).*

#### Table S8. Tobacco product, standardised by age and sex

| Model | Measure | None | Cigarette only | Hookah only | Cigarette and hookah | Other only |
| --- | --- | --- | --- | --- | --- | --- |
| Framingham (lab) | Mean risk | 11·4 (11·2–11·6) | 18·8 (17·3–20·3) | 19·6 (18·4–20·9) | — | 15·4 (13·2–17·5) |
| Framingham (lab) | High risk | 15·3 (14·5–16·1) | 32·6 (28·0–37·1) | 35·4 (31·0–39·8) | — | 20·9 (12·5–29·3) |
| Framingham (office) | Mean risk | 12·6 (12·5–12·8) | 19·9 (18·8–21·1) | 22·4 (21·0–23·8) | — | 16·2 (14·4–18·1) |
| Framingham (office) | High risk | 18·7 (18·1–19·3) | 39·8 (36·4–43·2) | 43·5 (39·9–47·1) | — | 25·8 (19·1–32·6) |
| Globorisk (lab) | Mean risk | 8·6 (8·4–8·8) | 13·3 (11·8–14·9) | 14·3 (13·3–15·4) | — | 12·4 (11·2–13·7) |
| Globorisk (lab) | High risk | 12·3 (11·8–12·8) | 22·4 (18·2–26·6) | 25·2 (21·9–28·5) | — | 14·1 (10·0–18·1) |
| Globorisk (office) | Mean risk | 9·2 (9·1–9·3) | 13·6 (13·0–14·2) | 15·3 (14·5–16·2) | — | 12·4 (11·3–13·5) |
| Globorisk (office) | High risk | 12·9 (12·5–13·2) | 20·5 (17·5–23·5) | 24·4 (20·9–27·9) | — | 16·9 (12·4–21·3) |
| WHO (lab) | Mean risk | 9·3 (9·2–9·4) | 14·7 (13·8–15·6) | 15·4 (14·6–16·2) | — | 11·4 (10·4–12·5) |
| WHO (lab) | High risk | 9·4 (8·7–10·0) | 24·8 (20·5–29·1) | 26·6 (23·3–29·8) | — | 13·6 (8·3–18·9) |
| WHO (non-lab) | Mean risk | 9·4 (9·4–9·5) | 14·9 (14·5–15·4) | 16·3 (15·6–17·0) | — | 11·5 (10·6–12·4) |
| WHO (non-lab) | High risk | 9·1 (8·7–9·4) | 22·4 (19·4–25·4) | 27·2 (23·4–31·0) | — | 16·0 (10·1–21·9) |
| SCORE2 family (high-risk region) | Mean risk | 6·4 (6·2–6·5) | 10·7 (9·8–11·6) | 11·5 (10·8–12·2) | — | 8·1 (7·3–8·9) |
| SCORE2 family (high-risk region) | High risk | 12·5 (11·9–13·2) | 33·5 (29·5–37·4) | 39·9 (33·8–46·0) | — | 19·9 (14·1–25·7) |
| PCE | Mean risk | 6·3 (6·2–6·4) | 11·1 (10·2–11·9) | 11·9 (11·0–12·8) | — | 9·4 (8·2–10·7) |
| PCE | High risk | 7·0 (6·4–7·6) | 15·3 (11·6–19·1) | 15·9 (12·7–19·1) | — | 12·8 (8·0–17·6) |
| PREVENT 10-y | Mean risk | 6·4 (6·2–6·5) | 9·7 (8·9–10·5) | 9·9 (9·2–10·5) | — | 7·8 (6·8–8·7) |
| PREVENT 10-y | High risk | 30·0 (29·0–31·0) | 48·0 (42·1–53·9) | 47·0 (41·6–52·3) | — | 34·1 (25·7–42·5) |

*Ages 40–74 years, prior CVD excluded, directly standardised to the 2016 census population aged 40–74 years by sex and 5-year age group (standard weights renormalised over the sex and age groups present); laboratory models in the laboratory step (laboratory weight), office models in everyone measured (physical-measurement weight); high risk at guideline thresholds; % (95% CI). — = fewer than 50 participants.*

#### Table S9. Sensitivity analyses: mean risk

| Model | Main analysis | Analysis B (everyone, labs imputed) | Complete-case | miceforest imputation | Any tobacco use as smoking | Strata: province × urban/rural | PSU = individual (v1 design) | Standard: 2021 projection | Standard: WHO world | Diabetes with severe kidney damage = very high (SCORE2 family) | Recalibrated to Iranian incidence (GBD 2023) |
|---|---|---|---|---|---|---|---|---|---|---|---|
| Framingham (lab) | 12·2 (12·0–12·5) | 12·1 (11·9–12·3) | 12·2 (12·0–12·5) | 12·2 (12·0–12·5) | 12·3 (12·0–12·5) | 12·2 (12·0–12·5) | 12·2 (12·0–12·5) | 12·3 (12·1–12·6) | 13·1 (12·8–13·4) | | 8·3 (8·1–8·5) |
| Framingham (office) | 13·5 (13·3–13·7) | 13·5 (13·3–13·7) | 13·5 (13·4–13·7) | 13·5 (13·3–13·7) | 13·6 (13·4–13·7) | 13·5 (13·3–13·7) | 13·5 (13·4–13·7) | 13·7 (13·5–13·8) | 14·6 (14·4–14·8) | | 8·1 (8·0–8·2) |
| Globorisk (lab) | 9·0 (8·8–9·2) | 8·9 (8·8–9·0) | 9·0 (8·8–9·2) | 9·0 (8·8–9·2) | 9·0 (8·9–9·2) | 9·0 (8·8–9·2) | 9·0 (8·8–9·2) | 9·2 (9·1–9·4) | 10·3 (10·1–10·5) | | 9·0 (8·8–9·2) |
| Globorisk (office) | 9·7 (9·6–9·8) | 9·7 (9·6–9·8) | 9·7 (9·6–9·8) | 9·7 (9·6–9·8) | 9·7 (9·6–9·8) | 9·7 (9·6–9·8) | 9·7 (9·6–9·7) | 9·9 (9·8–10·0) | 11·0 (10·9–11·2) | | 9·7 (9·6–9·8) |
| WHO (lab) | 9·9 (9·8–10·0) | 9·8 (9·7–9·9) | 9·9 (9·8–10·0) | 9·9 (9·8–10·0) | 9·9 (9·8–10·1) | 9·9 (9·8–10·0) | 9·9 (9·8–10·0) | 10·0 (9·9–10·2) | 10·7 (10·6–10·8) | | 9·9 (9·8–10·0) |
| WHO (non-lab) | 10·2 (10·1–10·2) | 10·2 (10·1–10·2) | 10·2 (10·1–10·3) | 10·2 (10·1–10·2) | 10·2 (10·1–10·3) | 10·2 (10·1–10·2) | 10·2 (10·1–10·2) | 10·3 (10·2–10·4) | 11·0 (10·9–11·1) | | 10·2 (10·1–10·2) |
| SCORE2 family (high-risk region) | 6·9 (6·7–7·0) | 6·8 (6·7–6·9) | 6·8 (6·7–6·9) | 6·9 (6·7–7·0) | 6·9 (6·7–7·0) | 6·9 (6·7–7·0) | 6·9 (6·7–7·0) | 7·0 (6·8–7·1) | 7·5 (7·4–7·7) | 6·9 (6·7–7·0) | 7·7 (7·5–7·8) |
| PCE | 6·8 (6·6–6·9) | 6·7 (6·6–6·8) | 6·8 (6·6–6·9) | 6·8 (6·6–6·9) | 6·8 (6·6–6·9) | 6·8 (6·6–6·9) | 6·8 (6·6–6·9) | 6·9 (6·7–7·0) | 7·6 (7·4–7·7) | | 7·5 (7·4–7·7) |
| PREVENT 10-y | 6·7 (6·5–6·8) | 6·6 (6·5–6·7) | 6·7 (6·6–6·8) | 6·7 (6·5–6·8) | 6·7 (6·6–6·8) | 6·7 (6·5–6·8) | 6·7 (6·6–6·8) | 6·7 (6·6–6·9) | 7·3 (7·2–7·4) | | 7·7 (7·6–7·9) |

*Ages 40–74 years, age-standardised to the 2016 census population aged 40–74, prior CVD excluded, laboratory models in the laboratory step (laboratory weight), office models in everyone measured (physical-measurement weight); % (95% CI).*

#### Table S10. Sensitivity analyses: high risk

| Model | Main analysis | Analysis B (everyone, labs imputed) | Complete-case | miceforest imputation | Any tobacco use as smoking | Strata: province × urban/rural | PSU = individual (v1 design) | Standard: 2021 projection | Standard: WHO world | Diabetes with severe kidney damage = very high (SCORE2 family) | Recalibrated to Iranian incidence (GBD 2023) | Excluding statin users |
|---|---|---|---|---|---|---|---|---|---|---|---|---|
| Framingham (lab) | 17·6 (16·8–18·5) | 17·5 (16·9–18·1) | 17·6 (16·8–18·5) | 17·6 (16·8–18·5) | 17·7 (16·9–18·6) | 17·6 (16·8–18·5) | 17·6 (16·8–18·5) | 18·0 (17·2–18·9) | 20·0 (19·1–21·0) | | 9·6 (9·0–10·3) | 17·6 (16·7–18·5) |
| Framingham (office) | 21·5 (20·9–22·1) | 21·5 (20·9–22·1) | 21·5 (20·9–22·2) | 21·5 (20·9–22·1) | 21·6 (21·0–22·2) | 21·5 (20·9–22·1) | 21·5 (20·9–22·1) | 22·0 (21·4–22·6) | 24·5 (23·8–25·2) | | 9·4 (8·9–9·9) | 20·5 (19·9–21·2) |
| Globorisk (lab) | 13·1 (12·6–13·6) | 13·0 (12·6–13·4) | 13·1 (12·5–13·6) | 13·1 (12·6–13·6) | 13·1 (12·6–13·7) | 13·1 (12·6–13·6) | 13·1 (12·6–13·6) | 13·8 (13·3–14·4) | 16·4 (15·8–17·0) | | 13·1 (12·6–13·6) | 12·9 (12·3–13·4) |
| Globorisk (office) | 13·6 (13·3–14·0) | 13·6 (13·3–13·9) | 13·6 (13·3–14·0) | 13·6 (13·3–14·0) | 13·6 (13·3–14·0) | 13·6 (13·3–14·0) | 13·6 (13·3–13·9) | 14·4 (14·1–14·8) | 17·2 (16·8–17·6) | | 13·6 (13·3–14·0) | 13·7 (13·3–14·0) |
| WHO (lab) | 11·0 (10·3–11·6) | 11·0 (10·6–11·5) | 10·9 (10·3–11·6) | 11·0 (10·3–11·6) | 11·0 (10·4–11·7) | 11·0 (10·3–11·6) | 11·0 (10·3–11·6) | 11·4 (10·7–12·1) | 13·4 (12·7–14·2) | | 11·0 (10·3–11·6) | 10·6 (9·8–11·4) |
| WHO (non-lab) | 10·6 (10·2–11·0) | 10·6 (10·2–11·0) | 10·6 (10·3–11·0) | 10·6 (10·2–11·0) | 10·7 (10·3–11·1) | 10·6 (10·2–11·0) | 10·6 (10·3–11·0) | 11·1 (10·7–11·5) | 13·3 (12·9–13·8) | | 10·6 (10·2–11·0) | 10·8 (10·3–11·2) |
| SCORE2 family (high-risk region) | 15·7 (14·9–16·5) | 15·4 (14·9–16·0) | 15·7 (14·9–16·4) | 15·7 (14·9–16·5) | 15·8 (15·0–16·6) | 15·7 (14·9–16·5) | 15·7 (14·9–16·5) | 16·4 (15·6–17·2) | 18·7 (17·8–19·5) | 16·0 (15·2–16·8) | 19·6 (18·7–20·5) | 15·8 (15·0–16·7) |
| PCE | 7·8 (7·2–8·4) | 7·7 (7·3–8·1) | 7·8 (7·2–8·4) | 7·8 (7·2–8·4) | 7·8 (7·2–8·4) | 7·8 (7·2–8·4) | 7·8 (7·2–8·4) | 8·1 (7·5–8·8) | 9·6 (8·9–10·3) | | 7·7 (7·1–8·3) | 7·6 (6·9–8·3) |
| PREVENT 10-y | 31·8 (30·9–32·7) | 30·8 (30·2–31·4) | 31·8 (30·9–32·7) | 31·8 (30·9–32·7) | 31·8 (30·9–32·7) | 31·8 (30·9–32·7) | 31·8 (30·9–32·7) | 32·5 (31·6–33·4) | 36·0 (35·0–36·9) | | 36·6 (35·7–37·6) | 31·3 (30·4–32·3) |

*Ages 40–74 years, age-standardised to the 2016 census population aged 40–74, prior CVD excluded, laboratory models in the laboratory step (laboratory weight), office models in everyone measured (physical-measurement weight); % (95% CI).*

#### Table S11. Participants with prior CVD by age

| Age, years | Prior CVD, n | in laboratory step, n | SMART-REACH applicable | Coronary heart disease only | Stroke only | Both |
| --- | --- | --- | --- | --- | --- | --- |
| 18–44 | 184 | 137 | no | | | |
| 45–80 | 1734 | 1284 | yes | | | |
| 81+ | 113 | 75 | no | | | |
| All ages | 2031 | 1496 | partly | 1637 | 206 | 188 |

*Raw data, all ages; cells <10 suppressed.*

#### Table S12. Cohen’s kappa, guideline threshold

| index | Framingham (lab) | Framingham (office) | Globorisk (lab) | Globorisk (office) | WHO (lab) | WHO (non-lab) | SCORE2 family (high-risk region) | PCE | PREVENT 10-y |
|---|---|---|---|---|---|---|---|---|---|
| Framingham (lab) | 1 | 0·73 (0·70–0·75) | 0·55 (0·52–0·58) | 0·50 (0·46–0·53) | 0·60 (0·57–0·63) | 0·51 (0·47–0·54) | 0·64 (0·62–0·67) | 0·55 (0·52–0·58) | 0·58 (0·56–0·60) |
| Framingham (office) | 0·73 (0·70–0·75) | 1 | 0·54 (0·51–0·57) | 0·52 (0·49–0·55) | 0·55 (0·53–0·58) | 0·51 (0·49–0·54) | 0·61 (0·59–0·64) | 0·46 (0·43–0·49) | 0·66 (0·64–0·69) |
| Globorisk (lab) | 0·55 (0·52–0·58) | 0·54 (0·51–0·57) | 1 | 0·78 (0·76–0·80) | 0·81 (0·78–0·83) | 0·73 (0·70–0·76) | 0·62 (0·59–0·65) | 0·60 (0·57–0·64) | 0·49 (0·47–0·52) |
| Globorisk (office) | 0·50 (0·46–0·53) | 0·52 (0·49–0·55) | 0·78 (0·76–0·80) | 1 | 0·65 (0·61–0·68) | 0·79 (0·77–0·82) | 0·68 (0·66–0·71) | 0·53 (0·50–0·57) | 0·52 (0·49–0·54) |
| WHO (lab) | 0·60 (0·57–0·63) | 0·55 (0·53–0·58) | 0·81 (0·78–0·83) | 0·65 (0·61–0·68) | 1 | 0·69 (0·66–0·72) | 0·59 (0·56–0·62) | 0·73 (0·71–0·76) | 0·42 (0·39–0·44) |
| WHO (non-lab) | 0·51 (0·47–0·54) | 0·51 (0·49–0·54) | 0·73 (0·70–0·76) | 0·79 (0·77–0·82) | 0·69 (0·66–0·72) | 1 | 0·63 (0·59–0·66) | 0·63 (0·59–0·66) | 0·41 (0·38–0·43) |
| SCORE2 family (high-risk region) | 0·64 (0·62–0·67) | 0·61 (0·59–0·64) | 0·62 (0·59–0·65) | 0·68 (0·66–0·71) | 0·59 (0·56–0·62) | 0·63 (0·59–0·66) | 1 | 0·49 (0·45–0·53) | 0·54 (0·52–0·57) |
| PCE | 0·55 (0·52–0·58) | 0·46 (0·43–0·49) | 0·60 (0·57–0·64) | 0·53 (0·50–0·57) | 0·73 (0·71–0·76) | 0·63 (0·59–0·66) | 0·49 (0·45–0·53) | 1 | 0·30 (0·28–0·33) |
| PREVENT 10-y | 0·58 (0·56–0·60) | 0·66 (0·64–0·69) | 0·49 (0·47–0·52) | 0·52 (0·49–0·54) | 0·42 (0·39–0·44) | 0·41 (0·38–0·43) | 0·54 (0·52–0·57) | 0·30 (0·28–0·33) | 1 |

*Laboratory step, ages 40–74, prior CVD excluded (~10 290 people per imputation); 95% CI from a Rao–Wu cluster bootstrap (500 replicates) pooled over imputations by Rubin’s rules.*

#### Table S13. Cohen’s kappa, uniform ≥10%

| index | Framingham (lab) | Framingham (office) | Globorisk (lab) | Globorisk (office) | WHO (lab) | WHO (non-lab) | SCORE2 family (high-risk region) | PCE | PREVENT 10-y |
|---|---|---|---|---|---|---|---|---|---|
| Framingham (lab) | 1 | 0·79 (0·77–0·81) | 0·60 (0·58–0·62) | 0·60 (0·58–0·62) | 0·70 (0·68–0·72) | 0·66 (0·64–0·68) | 0·53 (0·51–0·55) | 0·55 (0·53–0·57) | 0·53 (0·51–0·55) |
| Framingham (office) | 0·79 (0·77–0·81) | 1 | 0·55 (0·53–0·57) | 0·60 (0·58–0·62) | 0·67 (0·65–0·69) | 0·68 (0·66–0·70) | 0·47 (0·45–0·49) | 0·48 (0·46–0·50) | 0·49 (0·47–0·51) |
| Globorisk (lab) | 0·60 (0·58–0·62) | 0·55 (0·53–0·57) | 1 | 0·78 (0·76–0·79) | 0·77 (0·76–0·79) | 0·68 (0·66–0·70) | 0·81 (0·79–0·83) | 0·75 (0·73–0·77) | 0·81 (0·80–0·83) |
| Globorisk (office) | 0·60 (0·58–0·62) | 0·60 (0·58–0·62) | 0·78 (0·76–0·79) | 1 | 0·78 (0·77–0·80) | 0·81 (0·80–0·83) | 0·65 (0·63–0·67) | 0·69 (0·67–0·71) | 0·68 (0·66–0·70) |
| WHO (lab) | 0·70 (0·68–0·72) | 0·67 (0·65–0·69) | 0·77 (0·76–0·79) | 0·78 (0·77–0·80) | 1 | 0·78 (0·77–0·80) | 0·66 (0·64–0·68) | 0·63 (0·61–0·65) | 0·66 (0·64–0·68) |
| WHO (non-lab) | 0·66 (0·64–0·68) | 0·68 (0·66–0·70) | 0·68 (0·66–0·70) | 0·81 (0·80–0·83) | 0·78 (0·77–0·80) | 1 | 0·55 (0·52–0·57) | 0·57 (0·55–0·60) | 0·58 (0·56–0·60) |
| SCORE2 family (high-risk region) | 0·53 (0·51–0·55) | 0·47 (0·45–0·49) | 0·81 (0·79–0·83) | 0·65 (0·63–0·67) | 0·66 (0·64–0·68) | 0·55 (0·52–0·57) | 1 | 0·77 (0·75–0·79) | 0·83 (0·81–0·85) |
| PCE | 0·55 (0·53–0·57) | 0·48 (0·46–0·50) | 0·75 (0·73–0·77) | 0·69 (0·67–0·71) | 0·63 (0·61–0·65) | 0·57 (0·55–0·60) | 0·77 (0·75–0·79) | 1 | 0·76 (0·74–0·78) |
| PREVENT 10-y | 0·53 (0·51–0·55) | 0·49 (0·47–0·51) | 0·81 (0·80–0·83) | 0·68 (0·66–0·70) | 0·66 (0·64–0·68) | 0·58 (0·56–0·60) | 0·83 (0·81–0·85) | 0·76 (0·74–0·78) | 1 |

*Laboratory step, ages 40–74, prior CVD excluded (~10 290 people per imputation); 95% CI from a Rao–Wu cluster bootstrap (500 replicates) pooled over imputations by Rubin’s rules.*

##### Table S14. Cohen’s kappa, uniform ≥20%

| index | Framingham (lab) | Framingham (office) | Globorisk (lab) | Globorisk (office) | WHO (lab) | WHO (non-lab) | SCORE2 family (high-risk region) | PCE | PREVENT 10-y |
|---|---|---|---|---|---|---|---|---|---|
| Framingham (lab) | 1 | 0·73 (0·70–0·75) | 0·55 (0·52–0·58) | 0·50 (0·46–0·53) | 0·60 (0·57–0·63) | 0·51 (0·47–0·54) | 0·39 (0·36–0·43) | 0·55 (0·52–0·58) | 0·33 (0·30–0·37) |
| Framingham (office) | 0·73 (0·70–0·75) | 1 | 0·54 (0·51–0·57) | 0·52 (0·49–0·55) | 0·55 (0·53–0·58) | 0·51 (0·49–0·54) | 0·35 (0·32–0·38) | 0·46 (0·43–0·49) | 0·29 (0·26–0·31) |
| Globorisk (lab) | 0·55 (0·52–0·58) | 0·54 (0·51–0·57) | 1 | 0·78 (0·76–0·80) | 0·81 (0·78–0·83) | 0·73 (0·70–0·76) | 0·50 (0·46–0·54) | 0·60 (0·57–0·64) | 0·45 (0·42–0·49) |
| Globorisk (office) | 0·50 (0·46–0·53) | 0·52 (0·49–0·55) | 0·78 (0·76–0·80) | 1 | 0·65 (0·61–0·68) | 0·79 (0·77–0·82) | 0·37 (0·34–0·41) | 0·53 (0·50–0·57) | 0·39 (0·35–0·42) |
| WHO (lab) | 0·60 (0·57–0·63) | 0·55 (0·53–0·58) | 0·81 (0·78–0·83) | 0·65 (0·61–0·68) | 1 | 0·69 (0·66–0·72) | 0·58 (0·55–0·62) | 0·73 (0·71–0·76) | 0·52 (0·48–0·56) |
| WHO (non-lab) | 0·51 (0·47–0·54) | 0·51 (0·49–0·54) | 0·73 (0·70–0·76) | 0·79 (0·77–0·82) | 0·69 (0·66–0·72) | 1 | 0·41 (0·37–0·45) | 0·63 (0·59–0·66) | 0·45 (0·41–0·49) |
| SCORE2 family (high-risk region) | 0·39 (0·36–0·43) | 0·35 (0·32–0·38) | 0·50 (0·46–0·54) | 0·37 (0·34–0·41) | 0·58 (0·55–0·62) | 0·41 (0·37–0·45) | 1 | 0·59 (0·54–0·63) | 0·63 (0·58–0·67) |
| PCE | 0·55 (0·52–0·58) | 0·46 (0·43–0·49) | 0·60 (0·57–0·64) | 0·53 (0·50–0·57) | 0·73 (0·71–0·76) | 0·63 (0·59–0·66) | 0·59 (0·54–0·63) | 1 | 0·61 (0·56–0·65) |
| PREVENT 10-y | 0·33 (0·30–0·37) | 0·29 (0·26–0·31) | 0·45 (0·42–0·49) | 0·39 (0·35–0·42) | 0·52 (0·48–0·56) | 0·45 (0·41–0·49) | 0·63 (0·58–0·67) | 0·61 (0·56–0·65) | 1 |

*Laboratory step, ages 40–74, prior CVD excluded (~10 290 people per imputation); 95% CI from a Rao–Wu cluster bootstrap (500 replicates) pooled over imputations by Rubin’s rules.*

#### Table S15. Province: high-risk prevalence (%), rank and 95% rank interval

| Province | Framingham (lab) | Framingham (office) | Globorisk (lab) | Globorisk (office) | WHO (lab) | WHO (non-lab) | SCORE2 family (high-risk region) | PCE | PREVENT 10-y |
| --- | --- | --- | --- | --- | --- | --- | --- | --- | --- |
| Hormozgan | 23·5; rank 1 (1–18) | 23·0; rank 11 (1–30) | 13·2; rank 15 (1–31) | 15·3; rank 2 (1–30) | 14·7; rank 1 (1–23) | 13·2; rank 1 (1–29) | 21·7; rank 1 (1–8) | 11·4; rank 1 (1–23) | 35·6; rank 1 (1–22) |
| Kurdistan | 23·0; rank 2 (1–10) | 22·3; rank 16 (2–26) | 15·3; rank 1 (1–15) | 14·3; rank 7 (1–24) | 12·6; rank 7 (1–22) | 11·4; rank 10 (2–25) | 18·0; rank 4 (1–20) | 9·0; rank 8 (1–25) | 35·5; rank 2 (1–15) |
| Yazd | 21·9; rank 3 (1–19) | 25·2; rank 1 (1–14) | 14·2; rank 6 (1–25) | 14·1; rank 9 (3–21) | 13·5; rank 2 (1–19) | 10·7; rank 15 (5–26) | 15·1; rank 20 (6–27) | 7·9; rank 16 (4–29) | 31·9; rank 14 (1–30) |
| Chaharmahal and Bakhtiari | 21·3; rank 4 (1–14) | 24·5; rank 2 (1–19) | 11·6; rank 27 (15–29) | 12·2; rank 27 (15–30) | 10·2; rank 24 (8–28) | 11·4; rank 9 (2–22) | 17·0; rank 9 (2–21) | 8·5; rank 11 (3–25) | 29·5; rank 26 (9–31) |
| Khuzestan | 20·4; rank 5 (1–21) | 23·6; rank 6 (1–23) | 14·4; rank 3 (1–22) | 14·0; rank 12 (2–25) | 13·0; rank 4 (1–20) | 10·9; rank 13 (2–27) | 17·8; rank 5 (1–20) | 10·3; rank 2 (1–18) | 34·2; rank 3 (1–21) |
| Hamadan | 19·6; rank 6 (2–22) | 22·3; rank 15 (3–25) | 14·1; rank 8 (1–26) | 13·9; rank 13 (2–26) | 13·4; rank 3 (1–20) | 12·4; rank 3 (1–18) | 18·0; rank 3 (1–21) | 9·2; rank 6 (1–25) | 31·6; rank 17 (3–27) |
| West Azerbaijan | 19·4; rank 7 (3–22) | 22·0; rank 18 (3–27) | 12·7; rank 17 (4–28) | 13·6; rank 15 (2–28) | 11·0; rank 16 (5–27) | 10·2; rank 19 (5–30) | 19·5; rank 2 (1–13) | 9·3; rank 4 (2–20) | 32·6; rank 9 (3–23) |
| Razavi Khorasan | 19·1; rank 8 (3–23) | 23·4; rank 8 (2–21) | 13·9; rank 10 (2–24) | 15·5; rank 1 (1–12) | 11·9; rank 10 (3–25) | 12·5; rank 2 (1–15) | 17·0; rank 8 (2–22) | 8·0; rank 15 (4–26) | 31·3; rank 18 (6–28) |
| Bushehr | 19·0; rank 9 (2–25) | 23·4; rank 7 (1–22) | 14·4; rank 4 (1–24) | 14·1; rank 11 (2–26) | 12·9; rank 5 (1–23) | 12·3; rank 5 (1–19) | 15·2; rank 19 (5–28) | 8·7; rank 10 (2–24) | 32·7; rank 8 (1–28) |
| Golestan | 18·9; rank 10 (3–24) | 23·8; rank 5 (1–22) | 12·0; rank 24 (7–30) | 12·9; rank 21 (7–30) | 10·9; rank 18 (5–27) | 9·9; rank 24 (7–31) | 13·9; rank 23 (11–29) | 8·9; rank 9 (2–24) | 34·2; rank 4 (1–18) |
| Zanjan | 18·7; rank 11 (4–23) | 22·1; rank 17 (4–25) | 12·4; rank 21 (6–29) | 13·6; rank 16 (4–27) | 11·4; rank 11 (4–26) | 10·4; rank 17 (7–28) | 15·6; rank 15 (5–25) | 9·3; rank 5 (2–20) | 30·3; rank 22 (8–29) |
| Markazi | 18·0; rank 13 (4–26) | 21·1; rank 22 (6–28) | 11·8; rank 26 (11–29) | 11·7; rank 30 (18–31) | 8·3; rank 29 (12–31) | 11·0; rank 12 (2–25) | 14·9; rank 21 (5–28) | 6·5; rank 27 (7–30) | 29·8; rank 25 (9–30) |
| Isfahan | 18·0; rank 12 (6–23) | 24·2; rank 3 (1–18) | 13·5; rank 14 (4–22) | 14·8; rank 4 (1–17) | 11·9; rank 9 (4–21) | 11·6; rank 7 (2–20) | 16·0; rank 13 (6–21) | 8·3; rank 13 (5–23) | 30·5; rank 21 (9–28) |
| Lorestan | 17·9; rank 14 (3–27) | 21·1; rank 23 (5–29) | 14·3; rank 5 (1–25) | 12·4; rank 26 (10–30) | 12·7; rank 6 (1–24) | 9·2; rank 28 (13–31) | 17·2; rank 7 (2–22) | 7·4; rank 22 (5–29) | 32·0; rank 12 (3–27) |
| Ilam | 17·8; rank 15 (2–29) | 22·5; rank 14 (1–27) | 12·8; rank 16 (2–30) | 10·3; rank 31 (26–31) | 9·0; rank 27 (9–31) | 8·3; rank 30 (13–31) | 12·6; rank 27 (15–31) | 7·2; rank 24 (3–31) | 31·9; rank 13 (2–30) |
| East Azerbaijan | 17·6; rank 17 (4–27) | 23·4; rank 9 (2–22) | 13·8; rank 13 (2–26) | 13·8; rank 14 (2–27) | 11·2; rank 14 (2–29) | 12·3; rank 4 (1–18) | 15·7; rank 14 (3–27) | 9·8; rank 3 (1–24) | 27·2; rank 31 (13–31) |
| Fars | 17·6; rank 16 (6–26) | 22·0; rank 19 (5–25) | 14·1; rank 7 (2–17) | 14·4; rank 6 (2–20) | 11·0; rank 17 (5–27) | 11·9; rank 6 (2–19) | 15·6; rank 17 (5–25) | 6·0; rank 29 (15–31) | 31·1; rank 19 (6–28) |
| Ardabil | 17·4; rank 18 (4–28) | 21·2; rank 21 (4–29) | 12·4; rank 20 (5–30) | 14·1; rank 10 (2–24) | 10·0; rank 26 (3–31) | 10·0; rank 20 (4–31) | 17·3; rank 6 (2–21) | 7·9; rank 17 (3–29) | 34·0; rank 5 (1–23) |
| Kerman | 17·3; rank 19 (4–28) | 22·6; rank 13 (1–27) | 13·8; rank 12 (2–25) | 13·3; rank 19 (5–27) | 10·6; rank 22 (4–29) | 10·0; rank 23 (7–30) | 16·3; rank 11 (3–25) | 7·7; rank 18 (2–30) | 31·6; rank 15 (2–29) |
| Tehran | 17·2; rank 21 (6–27) | 18·6; rank 27 (22–30) | 12·5; rank 19 (5–28) | 12·6; rank 24 (15–28) | 10·3; rank 23 (5–29) | 9·5; rank 27 (17–30) | 16·2; rank 12 (3–25) | 7·4; rank 23 (4–30) | 33·9; rank 6 (1–19) |
| Qom | 17·2; rank 20 (3–29) | 23·2; rank 10 (1–26) | 12·2; rank 22 (6–30) | 14·2; rank 8 (2–26) | 10·7; rank 20 (5–29) | 9·7; rank 26 (8–31) | 14·1; rank 22 (4–30) | 6·9; rank 25 (3–31) | 33·2; rank 7 (1–28) |
| Gilan | 16·8; rank 22 (5–29) | 24·1; rank 4 (1–20) | 13·8; rank 11 (2–25) | 14·8; rank 5 (1–22) | 10·0; rank 25 (9–30) | 10·6; rank 16 (4–28) | 15·6; rank 16 (3–29) | 7·5; rank 20 (6–29) | 32·2; rank 10 (1–29) |
| Mazandaran | 16·2; rank 23 (8–29) | 21·0; rank 24 (4–28) | 14·5; rank 2 (1–18) | 13·2; rank 20 (6–28) | 11·0; rank 15 (4–26) | 8·9; rank 29 (15–31) | 13·2; rank 25 (15–30) | 7·5; rank 19 (5–29) | 30·2; rank 23 (8–29) |
| South Khorasan | 15·9; rank 24 (7–30) | 18·8; rank 26 (13–31) | 12·2; rank 23 (6–30) | 12·5; rank 25 (11–30) | 10·7; rank 19 (6–28) | 10·0; rank 21 (9–30) | 13·3; rank 24 (14–30) | 7·4; rank 21 (8–28) | 32·0; rank 11 (2–28) |
| North Khorasan | 15·6; rank 25 (11–30) | 22·0; rank 20 (4–26) | 12·6; rank 18 (7–28) | 15·1; rank 3 (1–14) | 11·4; rank 12 (3–27) | 11·3; rank 11 (2–26) | 16·4; rank 10 (3–25) | 8·2; rank 14 (3–29) | 29·9; rank 24 (7–31) |
| Kohgiluyeh and Boyer-Ahmad | 15·4; rank 26 (7–31) | 18·1; rank 29 (18–31) | 10·8; rank 29 (11–31) | 12·0; rank 29 (9–31) | 11·3; rank 13 (2–28) | 10·7; rank 14 (2–29) | 15·4; rank 18 (4–27) | 9·1; rank 7 (1–26) | 28·0; rank 29 (11–31) |
| Qazvin | 15·1; rank 27 (9–31) | 22·9; rank 12 (1–25) | 13·9; rank 9 (1–29) | 13·5; rank 18 (2–30) | 12·1; rank 8 (1–29) | 11·5; rank 8 (1–29) | 10·1; rank 31 (24–31) | 8·4; rank 12 (1–30) | 30·6; rank 20 (4–31) |

| Province | Framingham (lab) | Framingham (office) | Globorisk (lab) | Globorisk (office) | WHO (lab) | WHO (non-lab) | SCORE2 family (high-risk region) | PCE | PREVENT 10-y |
|---|---|---|---|---|---|---|---|---|---|
| Sistan and Baluchestan | 13·8; rank 28 (18–31) | 18·2; rank 28 (19–31) | 11·8; rank 25 (10–30) | 13·5; rank 17 (2–29) | 10·7; rank 21 (6–28) | 10·3; rank 18 (4–30) | 13·2; rank 26 (13–30) | 6·7; rank 26 (10–30) | 31·6; rank 16 (3–29) |
| Kermanshah | 13·4; rank 29 (20–31) | 17·6; rank 30 (21–31) | 9·3; rank 31 (25–31) | 12·8; rank 23 (7–30) | 6·7; rank 31 (27–31) | 8·3; rank 31 (19–31) | 12·4; rank 29 (16–31) | 4·7; rank 31 (22–31) | 27·6; rank 30 (16–31) |
| Semnan | 12·5; rank 30 (23–31) | 19·1; rank 25 (16–31) | 10·7; rank 30 (17–31) | 12·8; rank 22 (11–29) | 8·1; rank 30 (20–31) | 9·8; rank 25 (8–30) | 11·4; rank 30 (22–31) | 5·3; rank 30 (19–31) | 28·7; rank 27 (11–31) |
| Alborz | 11·7; rank 31 (19–31) | 16·3; rank 31 (25–31) | 10·8; rank 28 (14–31) | 12·2; rank 28 (11–31) | 8·5; rank 28 (17–31) | 10·0; rank 22 (7–30) | 12·6; rank 28 (10–31) | 6·1; rank 28 (11–31) | 28·6; rank 28 (8–31) |

*Ages 40–74 years, age-standardised to the 2016 census population aged 40–74, prior CVD excluded, laboratory models in the laboratory step (laboratory weight), office models in everyone measured (physical-measurement weight); % (95% CI). Rank 1 = highest; rank intervals from 1000 cluster-bootstrap replicates, each paired with one imputation.*

#### Table S16. Province: mean 10-year risk (%)

| province_code | Framingham (lab) | Framingham (office) | Globorisk (lab) | Globorisk (office) | WHO (lab) | WHO (non-lab) | SCORE2 family (high-risk region) | PCE | PREVENT 10-y |
|---|---|---|---|---|---|---|---|---|---|
| Markazi | 11·2 | 13·3 | 8·3 | 9·4 | 9·2 | 9·9 | 6·8 | 6·3 | 6·5 |
| Gilan | 12·6 | 14·4 | 9·3 | 9·7 | 10·2 | 10·4 | 6·9 | 6·8 | 6·9 |
| Mazandaran | 11·8 | 13·4 | 9·3 | 9·7 | 10·0 | 10·1 | 6·7 | 6·5 | 6·5 |
| East Azerbaijan | 13·1 | 14·5 | 9·0 | 10·2 | 9·9 | 10·7 | 6·8 | 7·2 | 6·8 |
| West Azerbaijan | 13·4 | 13·7 | 9·1 | 9·7 | 10·0 | 10·3 | 6·9 | 7·2 | 6·9 |
| Kermanshah | 11·1 | 11·9 | 7·8 | 8·9 | 9·0 | 9·6 | 6·1 | 5·9 | 6·0 |
| Khuzestan | 13·1 | 14·2 | 9·6 | 9·8 | 10·3 | 10·2 | 7·8 | 7·3 | 7·1 |
| Fars | 11·6 | 13·4 | 9·0 | 9·5 | 10·0 | 10·2 | 6·8 | 6·5 | 6·5 |
| Kerman | 12·6 | 13·3 | 8·9 | 9·3 | 10·0 | 10·1 | 6·6 | 6·8 | 6·6 |
| Razavi Khorasan | 12·5 | 14·2 | 9·7 | 10·3 | 10·3 | 10·6 | 7·1 | 7·1 | 6·7 |
| Isfahan | 11·9 | 13·9 | 9·0 | 9·9 | 9·8 | 10·3 | 6·6 | 6·7 | 6·4 |
| Sistan and Baluchestan | 11·2 | 12·4 | 8·6 | 9·6 | 9·8 | 10·2 | 6·5 | 6·2 | 6·6 |
| Kurdistan | 13·8 | 14·3 | 9·9 | 10·4 | 10·5 | 10·6 | 7·5 | 7·5 | 7·4 |
| Hamadan | 12·7 | 13·6 | 9·4 | 9·8 | 10·1 | 10·4 | 7·0 | 7·1 | 6·6 |
| Chaharmahal and Bakhtiari | 13·1 | 14·2 | 8·9 | 10·0 | 9·8 | 10·5 | 6·6 | 7·1 | 6·5 |
| Lorestan | 12·6 | 13·1 | 9·5 | 9·5 | 10·2 | 10·1 | 7·5 | 6·8 | 7·1 |
| Ilam | 12·2 | 12·7 | 8·8 | 9·4 | 9·8 | 9·9 | 6·8 | 6·7 | 6·5 |
| Kohgiluyeh and Boyer-Ahmad | 12·8 | 13·3 | 8·6 | 9·7 | 9·7 | 10·3 | 6·4 | 7·1 | 6·5 |
| Bushehr | 12·6 | 14·4 | 9·6 | 10·1 | 10·6 | 10·7 | 7·5 | 7·2 | 7·1 |
| Zanjan | 12·7 | 13·6 | 8·8 | 9·7 | 9·8 | 10·2 | 6·7 | 7·0 | 6·8 |
| Semnan | 10·9 | 12·6 | 8·1 | 9·0 | 9·0 | 9·6 | 6·0 | 6·0 | 6·5 |
| Yazd | 13·9 | 15·0 | 10·1 | 10·0 | 10·5 | 10·3 | 7·3 | 7·5 | 7·5 |
| Hormozgan | 13·7 | 14·9 | 9·6 | 10·3 | 10·7 | 10·9 | 8·0 | 7·6 | 7·4 |
| Tehran | 11·8 | 12·5 | 8·6 | 9·2 | 9·7 | 9·8 | 6·9 | 6·6 | 6·6 |
| Ardabil | 13·1 | 13·7 | 8·9 | 9·7 | 9·9 | 10·3 | 7·0 | 7·0 | 6·8 |
| Qom | 12·2 | 13·9 | 8·5 | 9·3 | 9·6 | 10·1 | 6·4 | 6·7 | 6·6 |
| Qazvin | 12·4 | 14·8 | 8·8 | 10·4 | 9·9 | 10·7 | 6·7 | 6·9 | 6·7 |
| Golestan | 12·8 | 14·8 | 9·6 | 10·3 | 10·4 | 10·6 | 7·0 | 7·0 | 6·8 |
| North Khorasan | 12·2 | 14·2 | 9·0 | 10·2 | 9·9 | 10·5 | 6·5 | 6·6 | 6·7 |
| South Khorasan | 12·0 | 13·5 | 9·3 | 9·4 | 10·1 | 10·0 | 6·5 | 6·5 | 6·6 |
| Alborz | 10·4 | 12·5 | 8·1 | 9·3 | 9·0 | 9·7 | 6·1 | 5·7 | 5·9 |

*Ages 40–74 years, age-standardised to the 2016 census population aged 40–74, prior CVD excluded, laboratory models in the laboratory step (laboratory weight), office models in everyone measured (physical-measurement weight); % (95% CI).*

**Table S17. Recalibration: predicted to expected 10-year risk before recalibration**

| Model | Sex | 40–44 | 45–49 | 50–54 | 55–59 | 60–64 | 65–69 | 70–74 | All ages, age-standardised |
|---|---|---|---|---|---|---|---|---|---|
| Framingham (lab) | Women | 1·89 | 1·76 | 1·77 | 1·54 | 1·41 | 1·31 | 1·04 | 1·47 |
| Framingham (lab) | Men | 2·15 | 1·85 | 1·68 | 1·75 | 1·62 | 1·44 | 1·39 | 1·67 |
| Framingham (office) | Women | 1·91 | 1·91 | 1·90 | 1·78 | 1·70 | 1·60 | 1·35 | 1·70 |
| Framingham (office) | Men | 2·23 | 1·92 | 1·83 | 1·82 | 1·84 | 1·61 | 1·46 | 1·79 |
| SCORE2 family (high-risk region) | Women | 0·80 | 0·88 | 1·00 | 1·04 | 1·14 | 1·17 | 1·00 | 1·04 |
| SCORE2 family (high-risk region) | Men | 0·91 | 0·77 | 0·71 | 0·75 | 0·79 | 0·74 | 0·78 | 0·77 |
| PCE | Women | 0·61 | 0·55 | 0·60 | 0·64 | 0·77 | 0·95 | 1·05 | 0·77 |
| PCE | Men | 0·90 | 0·84 | 0·82 | 0·95 | 1·02 | 1·01 | 1·10 | 0·95 |
| PREVENT 10-y | Women | 1·00 | 1·01 | 1·07 | 1·03 | 1·02 | 1·02 | 0·96 | 1·02 |
| PREVENT 10-y | Men | 0·78 | 0·70 | 0·68 | 0·74 | 0·77 | 0·74 | 0·77 | 0·74 |

*Survey-weighted mean predicted risk divided by expected risk from GBD 2023 incidence of ischaemic heart disease and stroke (2021), by sex and 5-year age group; ages 40–74 years, prior CVD excluded, analysis A, imputations 1–20. A ratio above 1 means the model predicts more events than the GBD incidence implies. Globorisk and the WHO models were not recalibrated. All ages: age-standardised predicted risk divided by age-standardised expected risk, each sex standardised to its own 2016 census population aged 40–74 years.*

#### Table S18. Step 3 participants compared with all participants aged 40–74 years

| Characteristic | All participants aged 40–74 years | Step 3 participants |
| --- | --- | --- |
| Age, years | 54·2 | 54·2 |
| Men, % | 44·0 | 44·0 |
| Urban residence, % | 76·1 | 76·0 |
| Current smoking, % | 13·9 | 13·5 |
| Diagnosed diabetes, % | 15·8 | 16·5 |
| Blood-pressure-lowering medication, % | 24·6 | 25·1 |
| Statin use, % | 13·6 | 14·0 |
| Prior CVD, % | 10·6 | 11·0 |
| Systolic blood pressure, mm Hg | 131·0 | 131·2 |
| Body-mass index, $kg/m^2$ | 28·1 | 28·0 |
| High risk, Framingham (office), % | 24·2 (23·3–25·0) | 24·1 (23·0–25·3) |
| High risk, Globorisk (office), % | 16·1 (15·3–16·8) | 16·2 (15·1–17·3) |
| High risk, WHO (non-lab), % | 12·3 (11·6–12·9) | 12·3 (11·4–13·3) |

*Characteristics: 15 611 participants aged 40–74 years, including prior CVD, of whom 11 543 took part in step 3; weighted mean or %, raw data. All participants are weighted with the questionnaire weight (physical-measurement weight for systolic blood pressure and body-mass index), step 3 participants with the laboratory weight. High risk: crude prevalence at the guideline threshold, prior CVD excluded, % (95% CI), in everyone measured (13 881, physical-measurement weight) and in step 3 participants (10 290, laboratory weight).*

### 3 Supplementary figures

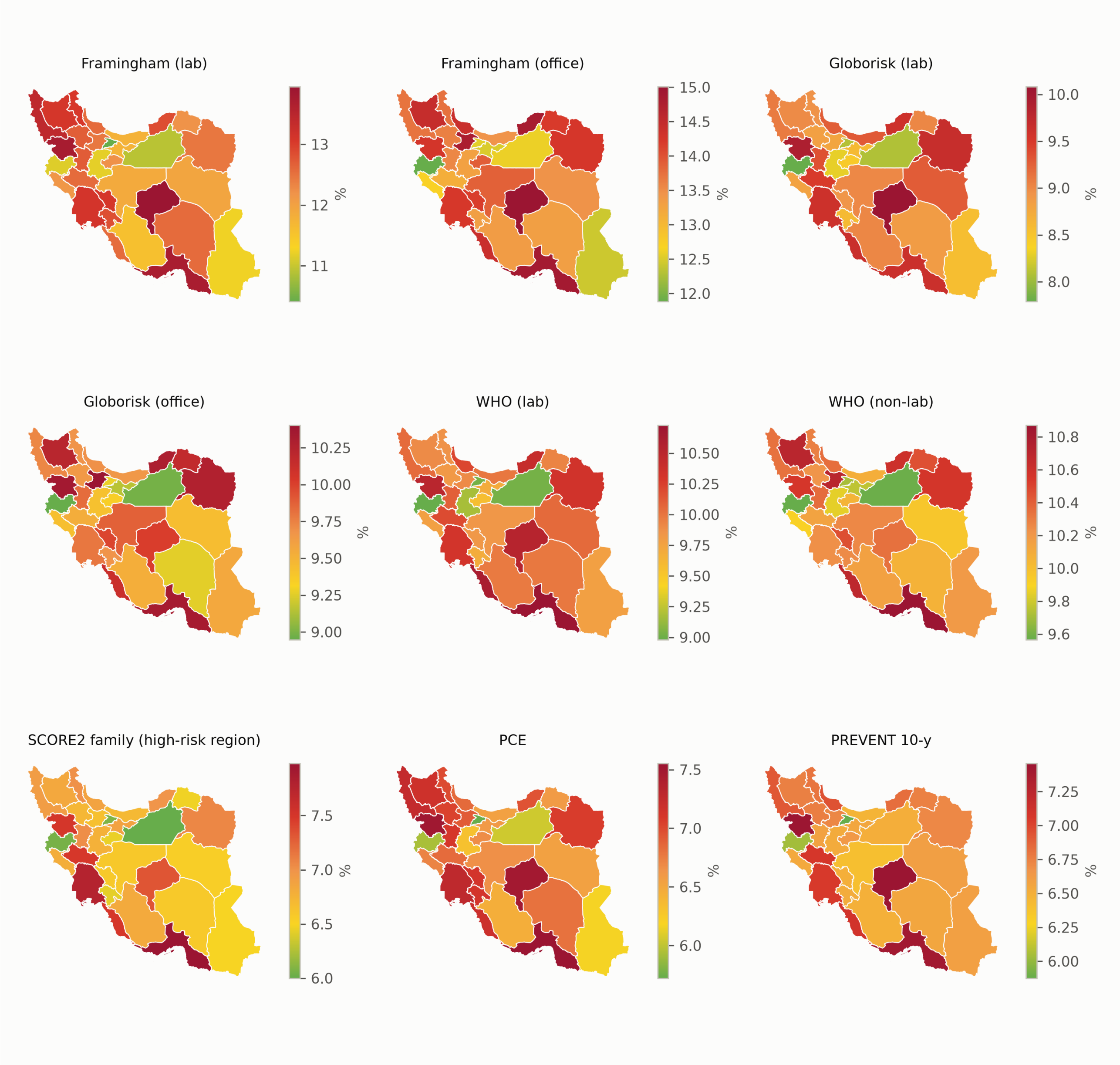


**Figure S1.** Age-standardised mean 10-year cardiovascular risk by province and model. Adults aged 40–74 years without prior CVD. Each panel has its own colour scale. Boundaries © OpenStreetMap contributors, geoBoundaries (ODbL).

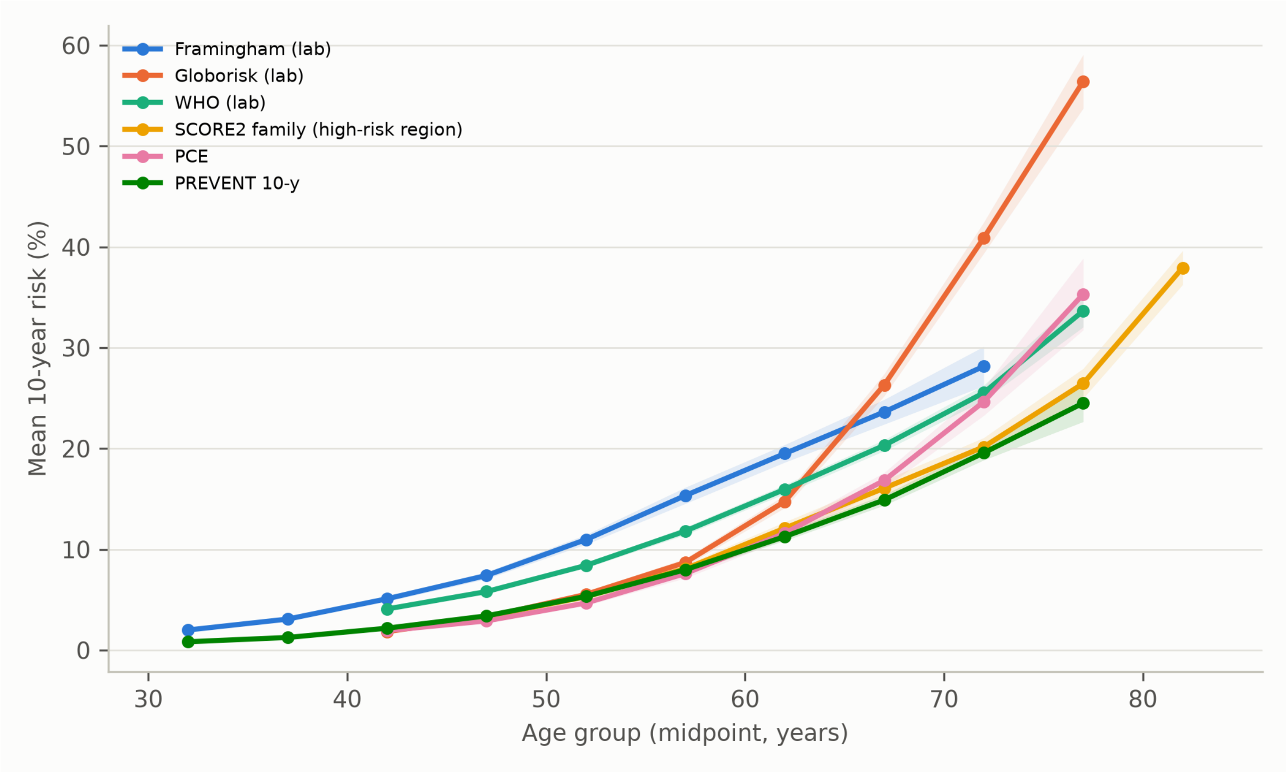


**Figure S2.** Mean 10-year cardiovascular risk by 5-year age group and model, each over its own age range. Shaded bands are 95% CIs.

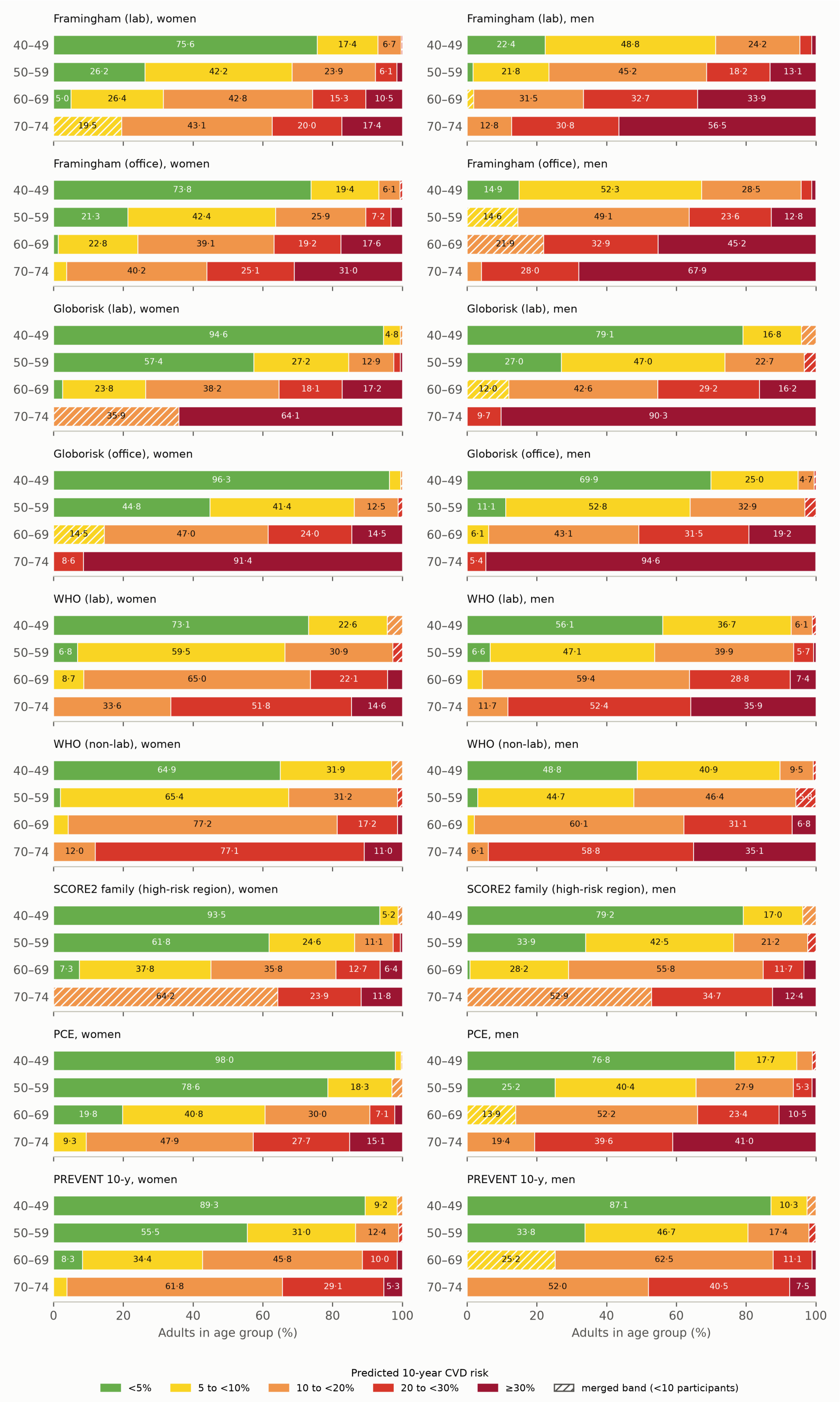


**Figure S3.** Distribution of predicted 10-year cardiovascular risk across five risk bands by 10-year age group, sex and model. Adults aged 40–74 years without prior CVD; weighted percentages, averaged over 20 imputations. For disclosure control, a band with fewer than ten participants in any imputation was merged with the adjacent band towards 10 to <20% (hatched, coloured as the band nearest 10 to <20%).

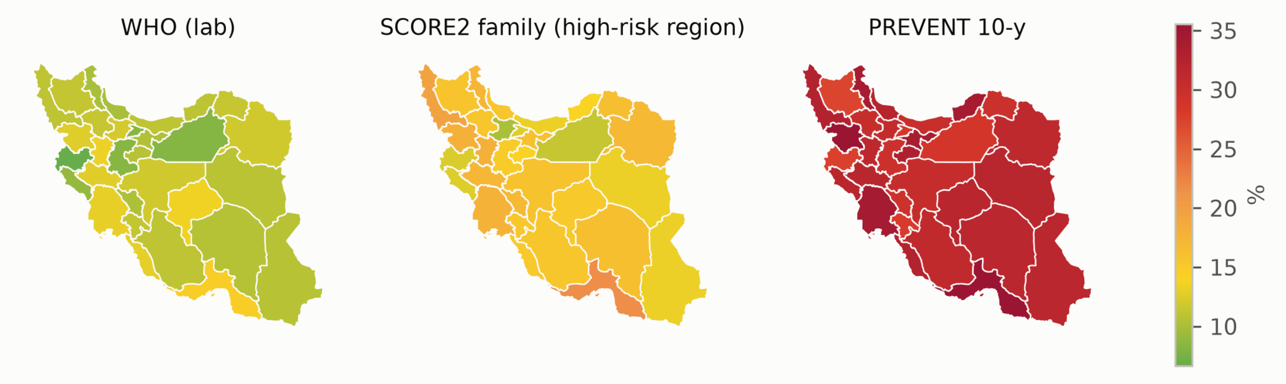


**Figure S4.** Age-standardised prevalence of high 10-year cardiovascular risk by province for three models (WHO laboratory, SCORE2 family, PREVENT) on one shared colour scale. Adults aged 40–74 years without prior CVD, guideline thresholds. Boundaries © OpenStreetMap contributors, geoBoundaries (ODbL).

### 4 Reporting checklists

Item wording is quoted from the STROBE statement (cross-sectional versions of design-specific items)[34] and the GATHER statement.[35]

#### 4.1 STROBE (cross-sectional studies)[34]

| Item | Recommendation | Where reported |
| --- | --- | --- |
| 1 | (a) Indicate the study’s design with a commonly used term in the title or the abstract; (b) provide in the abstract an informative and balanced summary of what was done and what was found | Title; Summary |
| 2 | Explain the scientific background and rationale for the investigation being reported | Introduction |
| 3 | State specific objectives, including any prespecified hypotheses | Introduction, final paragraph |
| 4 | Present key elements of study design early in the paper | Methods: study design and participants |
| 5 | Describe the setting, locations, and relevant dates, including periods of recruitment, exposure, follow-up, and data collection | Methods: study design and participants; appendix 1.1 |
| 6 | Give the eligibility criteria, and the sources and methods of selection of participants | Methods: study design and participants; appendix 1.1 |
| 7 | Clearly define all outcomes, exposures, predictors, potential confounders, and effect modifiers. Give diagnostic criteria, if applicable | Methods: variables; risk models and thresholds; appendix 1.2–1.3 |
| 8 | For each variable of interest, give sources of data and details of methods of assessment (measurement). Describe comparability of assessment methods if there is more than one group | Methods; appendix 1.1–1.2 |
| 9 | Describe any efforts to address potential sources of bias | Methods: populations and samples; Discussion: limitations |
| 10 | Explain how the study size was arrived at | Methods: study design and participants; Results, first paragraph; table 1 |
| 11 | Explain how quantitative variables were handled in the analyses. If applicable, describe which groupings were chosen and why | Methods: risk models and thresholds; appendix 1.2–1.3 |
| 12 | (a) Describe all statistical methods, including those used to control for confounding; (b) describe any methods used to examine subgroups and interactions; (c) explain how missing data were addressed; (d) if applicable, describe analytical methods taking account of sampling strategy; (e) describe any sensitivity analyses | Methods: statistical analysis; appendix 1.5–1.6 |
| 13 | (a) Report numbers of individuals at each stage of study—eg numbers potentially eligible, examined for eligibility, confirmed eligible, included in the study, completing follow-up, and analysed; (b) give reasons for non-participation at each stage; (c) consider use of a flow diagram | Methods: study design and participants; Results; table 1 |

| Item | Recommendation | Where reported |
| --- | --- | --- |
| 14 | (a) Give characteristics of study participants (eg demographic, clinical, social) and information on exposures and potential confounders; (b) indicate number of participants with missing data for each variable of interest | Table 1 (n observed) |
| 15 | Report numbers of outcome events or summary measures | Table 2 |
| 16 | (a) Give unadjusted estimates and, if applicable, confounder-adjusted estimates and their precision (eg, 95% confidence interval). Make clear which confounders were adjusted for and why they were included; (b) report category boundaries when continuous variables were categorized; (c) if relevant, consider translating estimates of relative risk into absolute risk for a meaningful time period | Results; table 2; figure 1 |
| 17 | Report other analyses done—eg analyses of subgroups and interactions, and sensitivity analyses | Results; tables S1–S18 |
| 18 | Summarise key results with reference to study objectives | Discussion, first paragraph |
| 19 | Discuss limitations of the study, taking into account sources of potential bias or imprecision. Discuss both direction and magnitude of any potential bias | Discussion |
| 20 | Give a cautious overall interpretation of results considering objectives, limitations, multiplicity of analyses, results from similar studies, and other relevant evidence | Discussion |
| 21 | Discuss the generalisability (external validity) of the study results | Discussion |
| 22 | Give the source of funding and the role of the funders for the present study and, if applicable, for the original study on which the present article is based | Summary; Methods: role of the funding source; appendix 1.1 (survey funding) |

#### 4.2 GATHER[35]

| Item | Recommendation | Where reported |
| --- | --- | --- |
| 1 | Define the indicator(s), populations (including age, sex, and geographic entities), and time period(s) for which estimates were made | Methods: risk models and thresholds; populations and samples |
| 2 | List the funding sources for the work | Summary; role of the funding source |
| 3 | Describe how the data were identified and how the data were accessed | Methods: study design and participants; Declarations: data sharing |
| 4 | Specify the inclusion and exclusion criteria. Identify all ad-hoc exclusions | Methods: study design and participants; appendix 1.1 |
| 5 | Provide information about all included data sources and their main characteristics. For each data source used, report reference information or contact name/institution, population represented, data collection method, year(s) of data collection, sex and age range, diagnostic criteria or measurement method, and sample size, as relevant | Methods; appendix 1.1–1.2 |

| Item | Recommendation | Where reported |
| --- | --- | --- |
| 6 | Identify and describe any categories of input data that have potentially important biases (eg, based on characteristics listed in item 5) | Discussion: limitations |
| 7 | Describe and give sources for any other data inputs | Methods (census standard population, GBD mortality rate, GBD incidence for recalibration) |
| 8 | Provide all data inputs in a file format from which data can be efficiently extracted (eg, a spreadsheet rather than a PDF), including all relevant meta-data listed in item 5. For any data inputs that cannot be shared because of ethical or legal reasons, such as third-party ownership, provide a contact name or the name of the institution that retains the right to the data | Individual data were accessed through a trusted research environment and cannot be shared under Ministry of Health and Medical Education policies; aggregate inputs are in this appendix |
| 9 | Provide a conceptual overview of the data analysis method. A diagram may be helpful | Methods: statistical analysis |
| 10 | Provide a detailed description of all steps of the analysis, including mathematical formulae. This description should cover, as relevant, data cleaning, data pre-processing, data adjustments and weighting of data sources, and mathematical or statistical model(s) | Appendix 1.1–1.6 |
| 11 | Describe how candidate models were evaluated and how the final model(s) were selected | Appendix 1.5 (imputation method) |
| 12 | Provide the results of an evaluation of model performance, if done, as well as the results of any relevant sensitivity analysis | Results; tables S9–S10 and S17 |
| 13 | Describe methods of calculating uncertainty of the estimates. State which sources of uncertainty were, and were not, accounted for in the uncertainty analysis | Methods: statistical analysis; appendix 1.6 |
| 14 | State how analytical or statistical source code used to generate estimates can be accessed | The analysis code is not publicly available |
| 15 | Provide published estimates in a file format from which data can be efficiently extracted | Appendix tables S1–S18 |
| 16 | Report a quantitative measure of the uncertainty of the estimates (eg, uncertainty intervals) | Tables 2 and S1–S18 (95% CIs, rank intervals) |
| 17 | Interpret results in light of existing evidence. If updating a previous set of estimates, describe the reasons for changes in estimates | Discussion |
| 18 | Discuss limitations of the estimates. Include a discussion of any modelling assumptions or data limitations that affect interpretation of the estimates | Discussion |
